# An integrated multi-omic study of attention-deficit/hyperactivity disorder across brain regions, cell types, and protein in the adult and prenatal brain

**DOI:** 10.64898/2026.12.21.26371166

**Authors:** Sarina Abrishamcar, Qile Dai, Qiang Liu, Jingjing Yang, Anke Hüls, Michael P. Epstein

**Affiliations:** Department of Epidemiology, Rollins School of Public Health, Emory University, Atlanta, GA; Department of Biostatistics and Bioinformatics, Rollins School of Public Health, Emory University, Atlanta, GA; Center for Computational and Quantitative Genetics, Department of Human Genetics, Emory University School of Medicine, Atlanta, GA, USA; Gangarosa Department of Environmental Health, Rollins School of Public Health, Emory University, Atlanta, GA

## Abstract

**Background:** Attention-deficit/hyperactivity disorder (ADHD) is a common and highly heritable neurodevelopmental disorder, affecting ∼7 million children (11.4%) in the U.S. While ADHD is highly heritable, the genetic mechanisms by which the disorder manifests across different brain regions and cell types in different developmental stages remain unclear. Here, we conducted a multi-omic transcriptome- and proteome-wide association study of ADHD to prioritize ADHD genes that modulate risk through gene regulation across adult and prenatal brain.

**Methods:** We integrated GWAS summary statistics from the most recent ADHD meta-analysis (38,691 cases and 186,843 controls) with 1) genetically predicted gene expression in three adult brain regions (cortex, basal ganglia and cerebellum), 2) genetically predicted gene expression from six cell types within dorsolateral prefrontal cortex (DLPFC), and 3) genetically predicted protein abundance from DLPFC. For each ADHD risk locus identified from transcriptome- and proteome-wide association analysis, we then performed fine-mapping, colocalization, integration of TWAS and colocalization (INTACT), and summary-data-based Mendelian Randomization (SMR). We further colocalized risk loci with QTLs from additional expression data from prenatal brain.

**Results:** We identified 42 genes at 14 loci whose genetically predicted expression or protein abundance was associated with ADHD and prioritized five genes (LSM6, GMPPB, ARTN, TMEM182, and XRN2), with *LSM6* and *GMPPB* providing the most robust evidence of involvement in the disorder. *LSM6* colocalized with ADHD in seven adult contexts, including DLPFC protein abundance (PP.H4 0.86-0.93), with greater predicted expression and protein abundance associated with higher ADHD risk (OR per SD 1.10-1.17). *GMPPB* was identified through protein abundance, was associated with higher ADHD risk (OR per SD 1.06-1.08), and colocalized with ADHD in prenatal brain (PP.H4=0.84). At the 1p34 locus, our analyses narrowed 20 genes to *ARTN*, which colocalized with ADHD in adult cerebellum (PP.H4=0.97).

**Conclusion:** By integrating multiple molecular layers and developmental stages, this study narrowed a large set of ADHD-associated genes to a small number of candidate genes (in particular, *LSM6* and *GMPPB*) involved in RNA processing and protein glycosylation across different tissue contexts. These findings suggest that some ADHD risk variants act on gene regulation as early as prenatal brain development and provide candidates for future functional studies.

## Introduction

Attention-deficit/hyperactivity disorder (ADHD) is an increasingly common neurodevelopmental disorder, affecting approximately 7 million children (11.4%) in the U.S. ^1^. Between 2016 and 2022, the number of children who had ever received an ADHD diagnosis increased by 1 million ^1^. Additionally, ADHD often co-occurs with other childhood psychopathologies such as learning disorders, anxiety or depression, and behavioral or conduct problems ^1^. Together these factors have been associated with missing key developmental milestones, decreased school performance, and decreased productivity in adulthood, highlighting the public health significance of ADHD and the importance of elucidating its underlying biological mechanisms. ADHD is one of the most heritable psychiatric conditions, with a recent meta-analysis of twin studies estimating the heritability to be between 77% and 88%^2^. Two large-scale genome-wide association studies (GWAS) meta-analyses conducted in 2018 (N=20,183 cases, N=35,191 controls) and 2023 (N = 38,691 cases, 186,843 controls) identified 12 and 27 risk loci associated with ADHD, respectively ^3,4^. SNP-based heritability estimates based on such GWAS data range from 0.14 to 0.22 ^3,4^. Together, these findings suggest that ADHD is highly polygenic and implicates thousands of common variants in its etiology.

Despite these recent GWAS findings, the underlying genetic architecture of ADHD, including the genes, cell types, and developmental periods through which ADHD risk variants act, remains largely unknown. Many of the associated variants reside in non-coding regions, making functional interpretation challenging ^5^. Non-coding SNPs are often implicated in complex disease and are hypothesized to regulate gene expression ^6^. Transcriptome-wide association studies (TWAS) can integrate expression quantitative trait loci (eQTL) with GWAS summary statistics to identify genes whose genetically regulated expression levels are associated with complex diseases like ADHD ^7–9^. Previous TWAS of the most recent ADHD GWAS, however, have focused exclusively on bulk brain tissue ^10,11^, which can mask cell-type-specific regulatory effects^12^. Moreover, such TWAS typically ignore potential ADHD-relevant tissues such as the cerebellum and basal ganglia. Additionally, existing TWAS of ADHD have relied on individual-level reference datasets of modest size rather than larger summary-level eQTL resources such as MetaBrain^13,14^ that can improve prediction of genetically regulated gene expression. Further, because genetic effects on mRNA levels are often buffered at the protein level^15^, and a substantial share of genetic effects on brain protein abundance act independently of mRNA^16^, proteome-wide association studies (PWAS) of ADHD can potentially capture genetic effects on protein abundance that a TWAS of the disorder cannot detect. Other studies of ADHD have used cortical single-nucleus eQTLs^17–19^ or brain proteins^20–23^, mainly with Mendelian Randomization (MR) or PWAS, but none has combined brain regions, cell types, protein, and prenatal brain and integrated these molecular layers for ADHD^24^. Most studies have used adult or prenatal brain QTLs alone, and few have combined them for ADHD^11,17^, so it remains unclear whether risk genes identified in adult brain are also regulated by ADHD risk variants during prenatal development.

Here, we conduct a comprehensive multi-omic TWAS and PWAS study of ADHD across bulk and cellular data in different brain contexts. We follow up significant findings with complementary fine-mapping, colocalization, and causal inference methods in both adult and prenatal brain. Specifically, we first perform a bulk TWAS that integrates ADHD GWAS summary statistics from the Psychiatric Genomics Consortium (n=225,534; case fraction =0.17) with summary eQTL data from MetaBrain for three functionally relevant ADHD-related brain regions (cortex, cerebellum, and basal ganglia)^4,25^. We then perform subsequent cell-type-specific TWAS for ADHD leveraging single-nucleus RNA sequencing (snRNA-seq) data from dorsolateral prefrontal cortex (DLPFC) as well as a bulk PWAS leveraging additional DLPFC proteomic data. We then examine each significant gene with follow-up analyses in adult brain, ending with colocalization with prenatal brain eQTLs and isoform QTLs (isoQTLs). Our objectives are to 1) identify genes whose genetically predicted expression or protein abundance is associated with ADHD risk across brain regions, cell types, and protein, 2) prioritize likely causal genes in loci with multiple significant genes using fine-mapping, colocalization, and their integration, 3) estimate the direction of effect of genetically predicted expression on ADHD risk using summary-data-based Mendelian Randomization (SMR & HEIDI), and 4) assess whether these regulatory effects are present in prenatal brain.

## Methods

### ADHD GWAS summary data

We used ADHD GWAS summary statistics from the 2023 Psychiatric Genomics Consortium meta-analysis, which included 38,691 ADHD cases and 186,843 controls, for a total sample size of 225,534 (case fraction=0.17) ^4^. These summary statistics were derived from European-ancestry GWAS meta-analyses using data from iPSYCH (25,895 cases; 37,148 controls) ^25,26^, deCODE genetics (8,281 cases; 137,993 controls), and data published from ten ADHD cohorts from the Psychiatric Genomics Consortium (4,515 cases; 11,702 controls) ^3^. GWAS was performed separately for iPSYCH1 and iPSYCH2 using dosage data and additive logistic regression, adjusting for the first ten principal components. GWAS for deCODE samples was conducted using dosage data and logistic regression, adjusting for sex, year of birth, and country of origin. To adjust for inflation due to population stratification and cryptic relatedness, test statistics were divided by the inflation factor estimated from LD score regression. GWAS summary statistics from the previous PGC ADHD GWAS were used for the ten ADHD cohorts ^3^. Meta-analysis of variants with imputation quality > 0.8 and MAF > 0.01 was conducted using fixed effects standard error meta-analysis with METAL ^27^. Variants that had an effective sample size greater than 60% were retained in the final summary statistics (6,774,244 variants). The study was approved by the local scientific ethics committees and institutional review boards, as described in Demontis et al. ^4^. The iPSYCH study was approved by the Scientific Ethics Committee in the Central Denmark Region and the Danish Data Protection Agency, and the need for specific informed consent was waived for research based on existing biobanks. The deCODE study was approved by the National Bioethics Committee of Iceland, and all deCODE participants gave informed consent.

### Molecular QTL reference data

We used four sources of molecular QTL data, covering bulk brain transcriptomic data, cell-type-specific transcriptomic data from the DLPFC, bulk proteomic abundance data from the DLPFC, and bulk transcriptomic data from the prenatal cortex. These comprise expression QTLs (eQTLs) for bulk tissue, cell types and prenatal cortex, and protein QTLs (pQTLs) for DLPFC protein.

#### Adult bulk brain eQTLs

We used genome-wide cis-eQTL summary statistics from MetaBrain for three brain regions, restricted to European ancestry: cortex (2,683 samples), basal ganglia (208 samples), and cerebellum (492 samples) ^28^. These summary data were generated using 8,613 bulk brain RNA-seq samples and 6,518 genotype samples across 14 publicly available datasets from seven major brain regions. Cis-eQTLs were defined as statistically significant (q-value <0.05) combinations of SNPs and genes within a 1 Mb window of the transcription start site. All contributing cohorts enrolled participants with informed consent and was approved by the local scientific ethics committees and institutional review boards, as described in de Klein et al. ^28^.

#### Adult single-nucleus RNA sequencing and protein data

We used single-nucleus RNA-sequencing (snRNA-seq) and proteomic data from the Religious Orders Study and Rush Memory and Aging Project (ROSMAP)^29^. The snRNA-seq data were profiled from 436 postmortem brain samples in the dorsolateral prefrontal cortex (DLPFC), of which 415 donors had WGS^12,30^. This resulted in transcriptomic profiles of 1,546,794 nuclei across six major cortical brain cell types: astrocytes (Ast), microglia (Mic), excitatory neurons (Ex), inhibitory neurons (In), oligodendrocytes (Oli), and oligodendrocyte precursor cells (OPCs). Raw read counts were summed into pseudobulk counts per gene for the six cell types, converted to counts per million, and log2 transformed. Expression was adjusted for sex, age at death, study (ROS or MAP) and the top 20 probabilistic estimation of expression residuals (PEER) factors.

Proteomics data were quantified from 716 postmortem brain samples of European ancestry in the DLPFC using tandem mass tag (TMT) mass spectrometry, all of whom also had WGS^31^. Quality control of the proteomics data has been described previously^31^. Briefly, protein abundance was scaled to the sample-specific total protein abundance, proteins missing in more than 50% of participants were excluded, remaining missing values were imputed with the cohort mean, and outlier samples were removed by iterative principal component analysis. Protein abundance was log2 transformed and adjusted for sex, age at death, postmortem interval, batch, and the top five genetic principal components.

The ROS and MAP studies were approved by an Institutional Review Board of Rush University Medical Center, and all participants signed informed consent, an Anatomical Gift Act, and a repository consent.

#### Prenatal cortex gene and isoform QTLs

We used prenatal cortex QTLs from Wen et al. 2024^24^ who uniformly processed genotype and RNA-seq data from five developing human brain datasets. Samples spanned 4 to 39 post-conception weeks, primarily from the first and second trimesters. Cis-eQTLs and cis isoform-level QTLs (isoQTLs) were adjusted for sex, age, the top five genetic principal components, and hidden covariates with prior (HCP) factors. For gene-level colocalization, eQTL summary statistics were available from 280 European-ancestry donors. IsoQTL summary statistics were available across all ancestries combined (n=629). Tissue collection and consent procedures are described in Wen et al.^24^.

### Bulk transcriptome-wide association study

We employed the OTTERS (Omnibus Transcriptome Test using Expression Reference Summary Data) framework to conduct two-stage TWAS using summary-level reference eQTL and GWAS data. The OTTERS framework has been described in detail in Dai et al.^14,32^. Briefly, in Stage 1, OTTERS leverages five PRS methods to train genetically regulated expression (GReX) regression prediction models where cis-eQTL coefficients were estimated for predicting the target gene expressions, using cis-eQTL summary-level data and GTEx V8 whole genome sequencing (WGS) data for European ancestry to construct the LD reference panel^33^. These cis-eQTL coefficients are used as variant weights, referred to as cis-eQTL weights, to conduct gene-based association tests. These PRS methods include pruning and thresholding with p-value thresholds of (i) 0.05 (P0.05) and (ii) 0.001 (P0.001) ^34^, (iii) frequentist LASSO regression model (lassosum) ^35,36^, (iv) nonparametric Bayesian Dirichlet process regression model (SDPR) ^37,38^, and (v) Bayesian multiple linear regression model with continuous shrinkage prior (PRS-CS) ^39^.

In Stage 2, OTTERS performs gene-based association testing for each training method using the cis-eQTL weights estimated from Stage 1 and summary-level GWAS data. This results in a set of five TWAS p-values for each training method. OTTERS then conducts an omnibus test using the aggregated Cauchy association omnibus test (ACAT-O), which aggregates p-values using the Cauchy distribution into a final OTTERS p-value ^40^. The ACAT-O test is widely used in hypothesis testing when combining multiple statistical methods for the same hypothesis and has been shown to improve power while controlling for the type I error rate ^40^. To account for potential inflation, we adjusted the p-values from each of the five methods for genomic control within each tissue before combining them with ACAT-O. Finally, we corrected for multiple testing using the Bonferroni threshold for the number of genes tested per tissue (18,298 to 18,314 genes; significance level *α* =2.7E-06).

### snTWAS and PWAS

We conducted a snTWAS of ADHD leveraging six DLPFC cell types and a PWAS of ADHD leveraging DLPFC protein abundance using TIGAR (Transcriptome-Integrated Genetic Association Resource) ^30,41,42^. Prediction weights were trained by Liu et al. in ROSMAP donors with both WGS and snRNA-seq or proteomic data, using cis variants within 1 Mb of the transcription start and end sites of each gene with three methods: nonparametric Bayesian Dirichlet process regression (TIGAR/DPR)^41^, elastic net with equal L1 and L2 penalties (PrediXcan/EN)^43^, and the best of top-QTL, LASSO, EN, and BLUP models selected by five-fold cross-validation (FUSION/Best Model)^8^. Models with a cross-validated R² > 0.5% were retained. For each gene or protein, TIGAR tested the association between ADHD and genetically predicted expression or protein abundance using the ADHD GWAS summary statistics, with ROSMAP WGS as the LD reference.

We adjusted snTWAS p-values for genomic control within each cell type and method. We combined the three p-values into one p-value per gene with ACAT-O and adjusted for multiple testing using the Bonferroni threshold (snTWAS significance level *α*= 3.3E-06 for ∼15,000 genes per cell type; PWAS significance level *α*= 6.1E-06, for 8,134 proteins). We refer to the three bulk tissues, six DLPFC cell types, and DLPFC protein as ten contexts.

### Fine-mapping significant genes

To identify independent risk genes, we conducted fine-mapping on approximately independent LD blocks^44^ that contained a genome-wide significant ADHD variant (P < 5E-08) and at least one significant gene using GIFT (gene-based integrative fine-mapping through conditional TWAS)^45^. We ran GIFT separately for each context in which a gene was significant (bulk TWAS, snTWAS, and PWAS). First, GIFT performs conditional joint TWAS analysis that tests each gene-trait association while conditioning on GReX of every gene with a prediction model in the block. Next, GIFT conducts fine-mapping by conducting a likelihood ratio test by comparing the full joint model to the reduced model excluding each candidate gene to generate conditional p-values. This yields frequentist p-values for fine-mapped gene prioritization. We performed GIFT analysis with the two-stage summary statistic implementation, using the weights (±1 Mb cis windows) from each prediction method (five for bulk TWAS, three for snTWAS and PWAS), using the discovery LD reference (GTEx V8 WGS for bulk TWAS and ROSMAP WGS for snTWAS and PWAS). GIFT regularized each LD matrix to account for mismatch between the GWAS and the reference panel. We excluded FUSION models with near-zero weights (maximum absolute weight below 10^−6^), whose predicted expression is nearly invariant and makes the joint model unstable. In each prediction model, genes with highly correlated GReX (r^2^ > 0.9) were represented by a single gene in the joint model, and the resulting GIFT P-value was assigned to every gene in the highly correlated set. Because GIFT yielded one p-value per prediction method for each gene in the LD block, we conducted ACAT-O to derive a final GIFT p-value for each gene. The GIFT p-value was corrected for multiple testing using the Benjamini-Hochberg false discovery rate (FDR) within each data layer at a 5% significance threshold. Significant genes in LD blocks without a genome-wide significant variant were not fine-mapped.

### Colocalization analysis

We conducted Bayesian colocalization using the SuSiE-based method implemented in the *coloc* R package (version 6.0.3) ^46^ for each significant gene in every context in which it was measured, across the gene body ± 500 kb. For bulk tissues, we used the published MetaBrain eQTL summary statistics. Per-variant QTL summary statistics were not available for the six cortical cell types and protein, so we estimated cis-eQTL and cis-pQTL effects by regressing the covariate-adjusted expression or protein abundance on each ROSMAP WGS variant within the gene body ± 500 kb, one variant at a time. We included variants with MAF > 1% and HWE P ≥ 1E-06. ROSMAP WGS served as the LD reference for all traits, and for the ADHD GWAS and MetaBrain eQTLs we regularized the LD matrix to account for mismatch with the reference panel. For each gene-context pair, SuSiE, allowing up to 10 signals per trait (L=10), was first used to derive credible sets of putative causal variants for the QTL and GWAS signals, which were then compared pairwise. When SuSiE did not identify a credible set for either trait, we used single-variant colocalization (*coloc.abf*) instead. Posterior probabilities (PP) were computed for five hypotheses (H0-no-association, H1-GWAS-only, H2-QTL-only, H3-independent-signals, or H4-shared-causal-variant). We set the prior probability of a shared causal variant to 5E-06, with evidence for strong colocalization defined as PP.H4 > 0.75 with overlapping GWAS and QTL credible sets (sharing a variant or containing a variant pair with r² ≥ 0.8), and suggestive colocalization defined as PP.H4 between 0.5 and 0.75. We defined evidence for distinct causal variants when PP.H3 > 0.75.

### Integration of colocalization and association evidence

We used INTACT (Integration of TWAS and Colocalization) to combine the association and colocalization evidence for each gene-context pair into a posterior probability that the gene is causal^47^. INTACT uses the colocalization probability (PP.H4) as a prior and updates it with the TWAS or PWAS z-score. We used the step prior, which sets the prior to zero when PP.H4 < 0.5, and adjusted for multiple testing using Bayesian FDR at 5% significance.

### Summary-data-based Mendelian Randomization

To estimate the direction of effect of genetically predicted expression or protein abundance on ADHD risk, we used summary-data-based Mendelian Randomization (SMR) with the heterogeneity in dependent instruments (HEIDI) test. SMR estimates the effect of genetically predicted expression or protein abundance on ADHD using the top cis-QTL as the instrument but cannot distinguish a causal effect from pleiotropy, while HEIDI assesses whether the association reflects a single shared variant rather than distinct variants in linkage^48^. For each gene-context pair of the significant genes with a cis-QTL at P < 1E-05, SMR used the top cis-QTL as the instrument, taken from the same QTL estimates used for colocalization, with ROSMAP WGS as the LD reference. We adjusted SMR p-values for multiple testing with the BH-FDR method across all tested pairs and considered a pair consistent with a single shared variant when the HEIDI p-value was ≥ 0.01. We report SMR estimates as odds ratio (OR) for ADHD per standard deviation (SD)^48,49^ increase in genetically predicted expression or protein abundance.

### Colocalization with prenatal cortex QTLs

To assess whether ADHD risk variants act on gene regulation during prenatal brain development, we tested colocalization between ADHD and every prenatal cortex gene within the ADHD loci defined by the significant genes (712 locus-gene pairs). Because no prenatal LD reference was available for SuSiE, we used single-variant colocalization (coloc.abf) with the same PP.H4 >0.75 threshold. For genes that were significant in INTACT and those that colocalized in prenatal cortex at the gene level, we repeated colocalization with prenatal isoQTLs for each transcript with data. We aligned alleles so that QTL effects are given for the ADHD risk allele.

### Functional enrichment analysis

We conducted over-representation analysis of significant genes using the GO biological process and Reactome gene sets using the *clusterProfiler* R package with BH-FDR correction ^50^. The background was set as all 18,316 genes tested in any context.

## Results

### Discovery of 42 genes across bulk tissue, cell types, and protein

We integrated summary statistics from the 2023 PGC ADHD GWAS meta-analysis (38,691 cases and 186,843 controls of European ancestry) with expression and protein QTL reference data from adult brain (MetaBrain bulk cortex, cerebellum, and basal ganglia tissue; ROSMAP DLPFC snRNA-seq and proteomics) and from prenatal cortex (Figure 1a). We first report the genes discovered by bulk TWAS, snTWAS, and PWAS, and then follow-up analyses used to prioritize likely causal genes: fine-mapping, colocalization, INTACT, SMR, and colocalization with prenatal cortex QTLs (Figure 1b).

**Figure 1.**
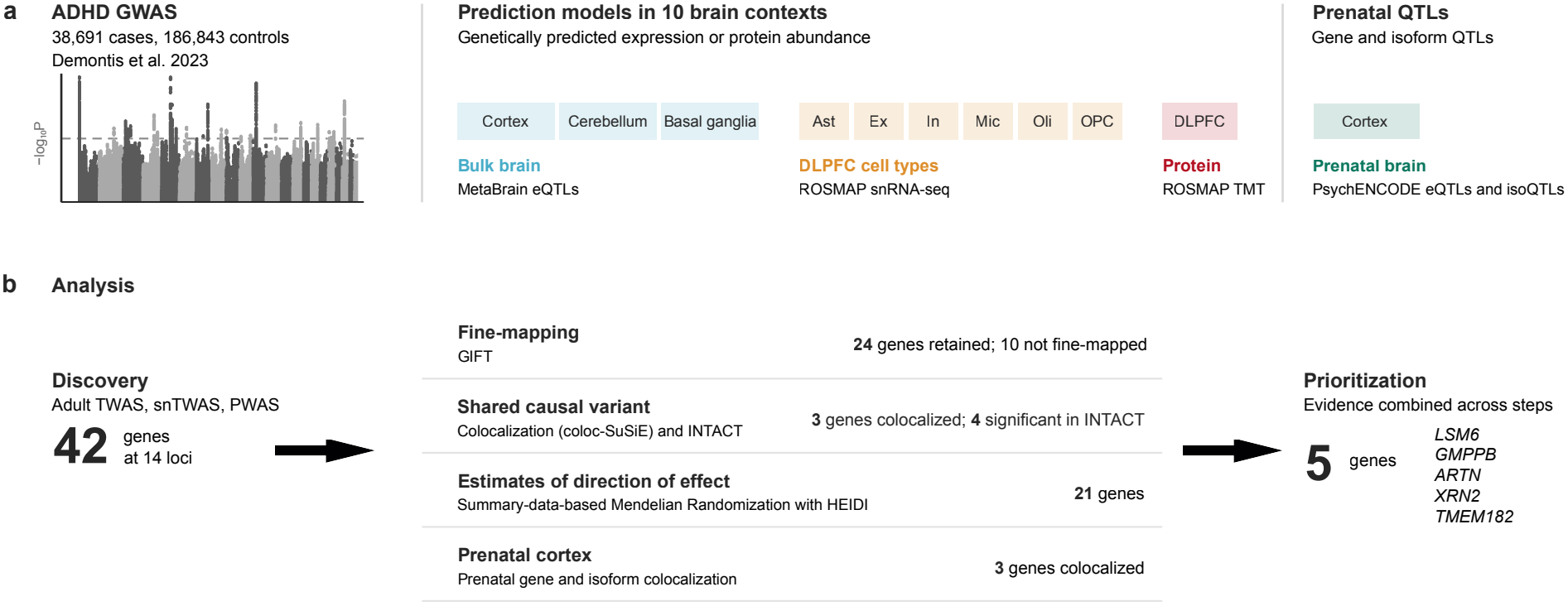
Data and analysis workflow. **(a) Data**. The attention deficit/hyperactivity disorder (ADHD) GWAS (Demontis et al. 2023) was integrated with models of genetically predicted gene expression or protein abundance in 10 adult brain contexts: bulk cortex, cerebellum, and basal ganglia (MetaBrain eQTLs); six DLPFC cell types (ROSMAP single-nucleus RNA sequencing); and protein abundance in the DLPFC (ROSMAP tandem mass tag proteomics). Prenatal brain (cortex) gene and isoform QTLs (PsychENCODE; Wen et al. 2024) were used for colocalization. **(b) Analysis**. Discovery by bulk transcriptome-wide association study (TWAS), single-nucleus TWAS (snTWAS), and proteome-wide association study (PWAS) identified 42 Bonferroni-significant genes at 14 loci. Each gene was followed up with conditional fine-mapping (GIFT; 24 genes retained in at least one context, 10 not fine-mapped); colocalization (coloc-SuSiE) and integration of TWAS and colocalization (INTACT) (3 genes colocalized with ADHD at PP.H4 > 0.75; 4 significant in INTACT); summary-data-based Mendelian Randomization (SMR) with the heterogeneity in dependent instruments (HEIDI) test (21 genes with SMR false discovery rate below 5% that passed HEIDI); and colocalization with prenatal cortex gene and isoform QTLs (3 genes colocalized). Combining evidence across steps prioritized 5 genes: *LSM6, GMPPB, ARTN, XRN2, TMEM182.* ADHD, attention deficit/hyperactivity disorder; eQTL, expression quantitative trait loci; Ast, astrocytes; Ex, excitatory neurons; In, inhibitory neurons; Mic, microglia; Oli, oligodendrocytes; OPC, oligodendrocyte precursor cells; DLPFC, dorsolateral prefrontal cortex; TMT, tandem mass tag; isoQTLs, isoform QTL; GIFT, Gene-based integrative fine-mapping through conditional TWAS; INTACT, integration of TWAS and colocalization; HEIDI, heterogeneity in dependent instruments

Test statistics were moderately inflated in the bulk TWAS and snTWAS before genomic control, in line with the original ADHD GWAS meta-analysis (λ=1.30) which the authors demonstrated to be mostly explained by polygenicity (90%). Aiming for conservative inference, we adjusted the bulk TWAS and snTWAS p-values of each prediction method by the genomic control factor before combining them with ACAT-O (Supplementary Figures 1 and 2).

We tested genetically predicted expression and protein abundance for association with ADHD across ten contexts: bulk cortex, basal ganglia, and cerebellum, six DLPFC cell types, and bulk DLPFC protein abundance. We conducted bulk TWAS for three tissues, snTWAS for six DLPFC cell types, and a PWAS for the DLPFC proteins (Figure 1). We identified 42 genes at 14 loci whose genetically predicted expression or protein abundance was associated with ADHD in at least one of ten contexts (Figure 2; Extended Data Figure 1; Supplementary Table 1). The bulk TWAS identified 25 Bonferroni-significant genes in 32 gene-tissue pairs, including 13 in cortex, 14 in cerebellum, and 5 in basal ganglia. The snTWAS identified 17 Bonferroni-significant genes in 24 gene-cell type pairs, and the PWAS identified 10 Bonferroni-significant proteins.

**Figure 2.**
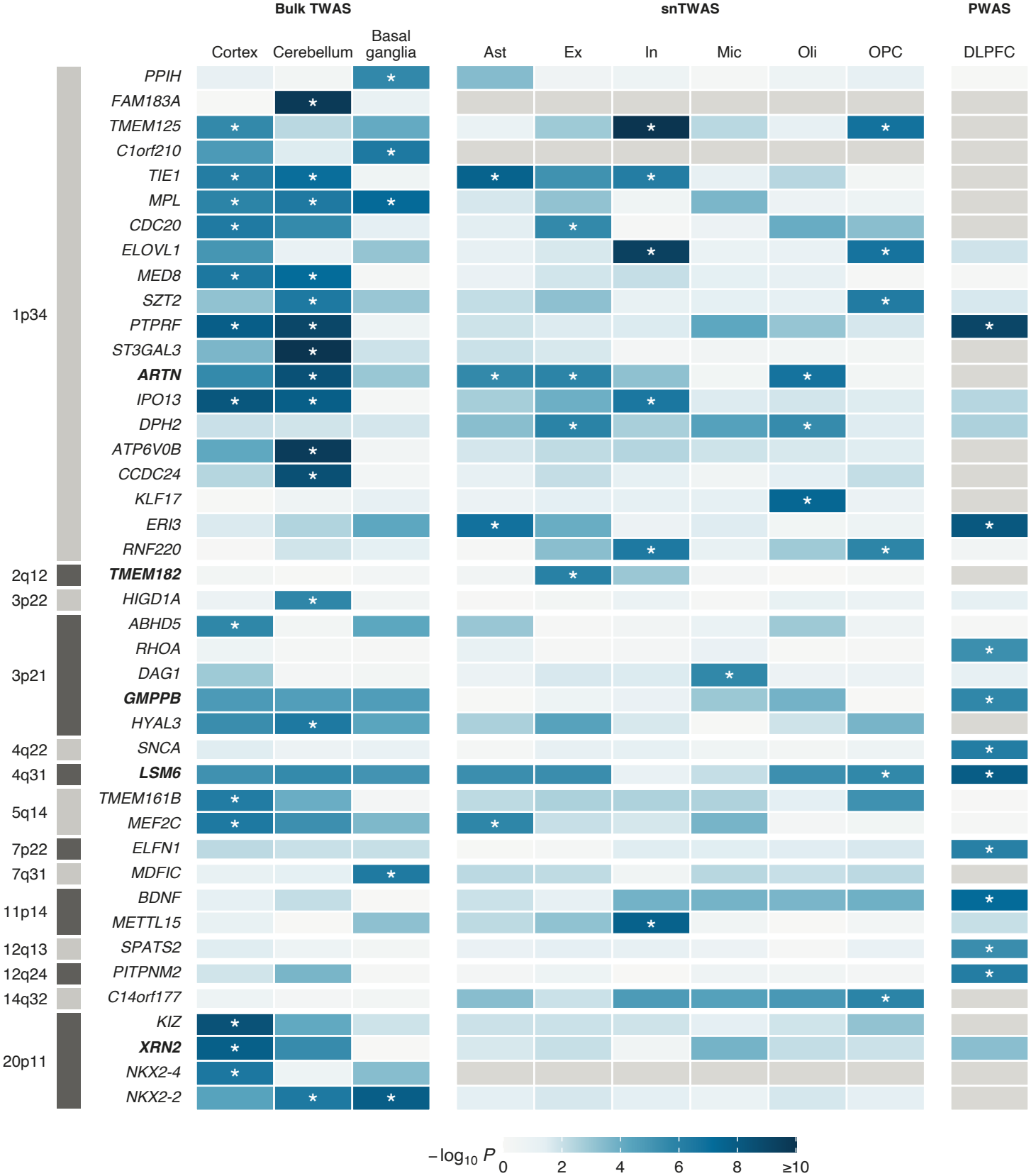
Genes associated with ADHD in bulk TWAS, snTWAS, and PWAS. Heatmap of −log_10_ P for the 42 genes significant in at least one analysis (rows) in each of the contexts (columns): bulk cortex, cerebellum, and basal ganglia (TWAS), six DLPFC cell types (snTWAS), and DLPFC protein (PWAS). Genes are in genome order and grouped by locus. Asterisks mark genes significant at the Bonferroni threshold for that analysis. Dark gray cells: Gene not tested in that context. The five prioritized genes are shown in bold. TWAS; transcriptome-wide association study; snTWAS, single-nucleus TWAS; PWAS, proteome-wide association study; Ast, astrocytes; Ex, excitatory neurons; In, inhibitory neurons; Mic, microglia; Oli, oligodendrocytes; OPC, oligodendrocyte precursor cells; DLPFC, dorsolateral prefrontal cortex

Ten genes were significant in two of the bulk TWAS, snTWAS, and PWAS analyses: *ARTN*, *CDC20*, *ERI3*, *IPO13*, *LSM6*, *MEF2C*, *PTPRF*, *SZT2*, *TIE1*, and *TMEM125*. No gene was significant across all three analyses. Twenty of the 42 genes were located at the 1p34 locus.

Of the ten genes significant in two analyses, seven overlapped between the bulk TWAS and snTWAS. Five were significant in bulk cortex and in at least one cell type: *CDC20* in Ex, *MEF2C* in Ast, *IPO13* in In, *TIE1* in Ast and In, and *TMEM125* in In and OPCs. *IPO13* and *TIE1* were also significant in bulk cerebellum. *ARTN* was significant in bulk cerebellum and Ast, Ex, and Oli, the only gene significant in more than two cell types. *SZT2* was significant in bulk cerebellum and OPCs. *PTPRF* was significant in bulk cortex and cerebellum and in the PWAS, and *ERI3* and *LSM6* were significant in the PWAS and in Ast and OPCs, respectively (Figure 2).

Of the 42 genes, 37 lay within 1.5 Mb of a genome-wide significant lead variant from Demontis et al. in the primary ADHD GWAS meta-analysis. The remaining five (*TMEM182*, *SNCA*, *PITPNM2*, *ELFN1*, and *SPATS2*) were outside these loci, and *TMEM182* was identified only in Ex in the snTWAS, while *SNCA*, *PITPNM2*, *ELFN1*, and *SPATS2* were identified only in the PWAS.

### Fine-mapping

Because neighboring non-causal genes can be associated with ADHD through LD with a nearby causal gene and neighboring genes often share tested SNPs in their TWAS/PWAS analyses, we fine-mapped LD blocks containing significant genes using Gene-based Integrative Fine-mapping through conditional TWAS (GIFT), which tests each gene conditional on the predicted expression of all genes in the block. Of the 66 gene-context pairs, 54 were in eight LD blocks that contained a genome-wide significant ADHD variant. The remaining 12 pairs (10 genes) were in blocks with a genome-wide significant variant and were not fine-mapped. Of the 54 fine-mapped pairs, 29 survived GIFT (FDR < 0.05) and 25 did not. Because 7 of the 15 genes that failed GIFT in one context survived in another, 24 of the 42 genes were supported in at least one context (Supplementary Figure 3; Supplementary Table 2). Fine-mapping was most informative at 1p34, where conditioning on all genes in the block resolved the region from six genes to *IPO13*, in bulk cortex, and from ten genes to *ST3GAL3* and *ATP6V0B* in bulk cerebellum. Four genes in this locus did not survive in GIFT in any context in which they were tested (*ARTN*, *CCDC24*, *MED8*, and *SZT2*). In bulk cerebellum, *ARTN* could not be distinguished from *ATP6V0B* in the P0.001 model or from *CCDC24* in the P0.05 model. Four other genes (*C1orf210*, *FAM183A*, *PPIH*, and *TMEM125*) lay in an adjacent LD block without a genome-wide significant variant and therefore were not fine-mapped.

### Colocalization and integration with association evidence

A TWAS association can arise when the QTL and GWAS signals have different causal variants in LD, so we conducted Bayesian colocalization to test whether they share a causal variant. Of the 384 gene-context pairs tested (42 discovery genes across all available contexts), 9 colocalized with ADHD (PP.H4 > 0.75 with overlapping credible sets), and these involved three genes (Figure 3; Extended Data Figure 2; Supplementary Table 3). *LSM6* colocalized in seven contexts, including bulk cortex (PP.H4=0.93), basal ganglia (0.91), cerebellum (0.90), cortical protein (0.89), Oli (0.87), Ast (0.86), and Ex (0.86). *ARTN* colocalized in bulk cerebellum (PP.H4=0.97) and *TMEM182* colocalized in Ex (PP.H4=0.79) (Supplementary Figures 4 and 5). The *ARTN* cerebellar eQTL credible set shared 12 variants with the ADHD credible set at 1p34, with lead variants in high LD (r²=0.95). At 3p21, SuSiE did not identify ADHD credible sets, so we used single-variant colocalization. *GMPPB* showed suggestive colocalization in four contexts (PP.H4 0.66-0.74), and its QTL lead variants were in weak LD with the ADHD lead variant (r² ≈ 0.25).

**Figure 3.**
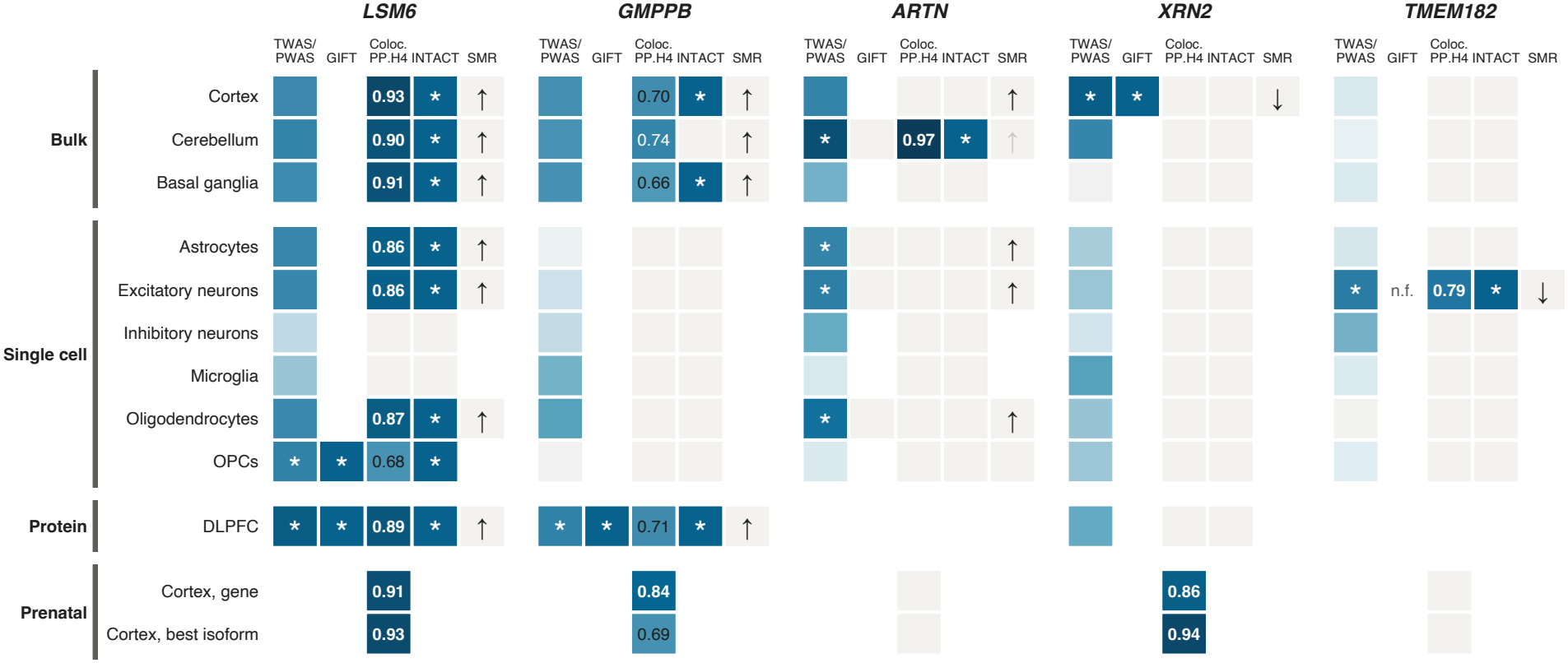
Evidence for a shared causal variant across brain contexts for the five prioritized genes. Each panel shows one prioritized gene. Rows are contexts grouped by data layer (bulk, single cell, protein, and prenatal) and columns are follow-up analyses. (Rows) <u>Prenatal cortex, best isoform</u>: the highest PP.H4 among the gene’s transcripts. (Columns) <u>TWAS/PWAS</u>: shading shows −log10 P and asterisks mark significance at the discovery Bonferroni threshold. <u>GIFT</u>: asterisks mark genes significant at FDR < 5% in GIFT fine-mapping, conditional on all genes in the LD block. Cells marked with n.f. denote genes that could not be fine-mapped because their LD block contained no genome-wide significant ADHD variant. <u>Coloc. PP.H4</u>: posterior probability that ADHD and the gene’s expression or protein shared a causal variant. <u>INTACT</u>: asterisks mark contexts significant at a Bayesian FDR of 5%. <u>SMR</u>: arrows show the direction of effect where the SMR test has an FDR below 5%. An upward arrow denotes higher genetically predicted expression or protein associated with higher ADHD risk. Gray arrows pass SMR but fail the HEIDI test for a single shared variant. Gray: tested but no evidence. Blank: not tested. Prenatal cortex data were used for colocalization only. TWAS, transcriptome-wide association study, PWAS, proteome-wide association study; GIFT, Gene-based integrative fine-mapping through conditional TWAS; INTACT, Integration of TWAS and Colocalization; SMR, summary-data-based Mendelian Randomization; DLPFC, dorsolateral prefrontal cortex; OPCs, oligodendrocyte precursor cells

We combined colocalization and xWAS evidence with INTACT, which uses the colocalization probability as a prior and updates it with the association z-score. Across the same 384 gene-context pairs, INTACT identified 13 significant gene-context pairs for four genes (Extended Data Figure 3; Supplementary Figure 6; Supplementary Table 4): *LSM6* in eight contexts, *GMPPB* in DLPFC protein, bulk cortex, and basal ganglia, *ARTN* in bulk cerebellum, and *TMEM182* in excitatory neurons. *GMPPB* in cerebellum had a suggestive PP.H4 (0.74) but was not significant in INTACT (posterior probability 0.85).

### SMR estimates of effect direction and HEIDI tests for a shared causal variant

We used SMR to estimate whether higher genetically predicted expression or protein abundance increases or decreases ADHD risk. Because an SMR association can also arise when separate causal variants for the QTL and ADHD are in LD, we used the HEIDI test to distinguish a single shared variant from linkage. SMR was statistically significant for 46 of 67 gene-context pairs with a cis-QTL at P < 1E-05 (FDR < 0.05) and 39 of these, for 21 genes, passed the HEIDI test (Extended Data Figure 4; Supplementary Table 5). Higher genetically predicted *LSM6* expression or protein was associated with higher ADHD risk in all seven contexts in which it colocalized (OR per SD 1.10-1.17), with the largest magnitudes of effect for oli (OR=1.17, 95% CI: 1.08, 1.28) and DLPFC protein (OR=1.16, 95% CI: 1.08, 1.23) (Figure 4b). Higher *GMPPB* expression or protein was also associated with higher risk in bulk cortex, basal ganglia, cerebellum, and DLPFC protein (OR per SD 1.06-1.08) (Figure 5b). By contrast, higher *TMEM182* expression in excitatory neurons was associated with lower ADHD risk (OR=0.87, 95% CI: 0.80, 0.95).

**Figure 4.**
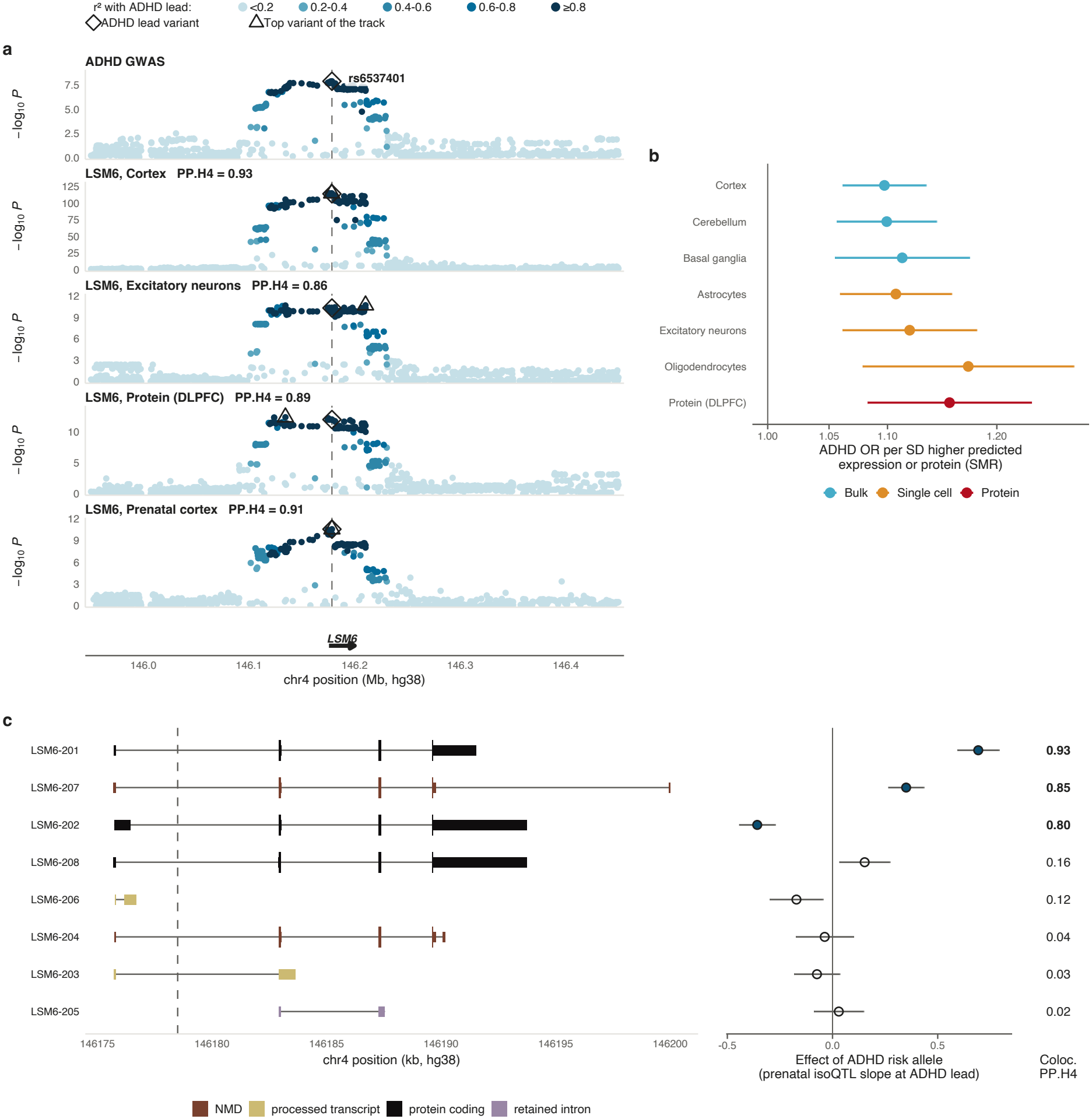
*LSM6* at 4q31. **(a)** Regional association for ADHD and for *LSM6* expression or protein in bulk cortex, excitatory neurons, DLPFC protein, and prenatal cortex (chr4:145.95-146.45 Mb, hg38). Points are colored by r² with the ADHD lead variant rs6537401 (diamond; dashed line). The triangle marks the strongest variant in each track. Track titles denote the colocalization PP.H4. QTL tracks show the variants present in both the QTL data and the ADHD GWAS, which are the variants entering colocalization. **(b)** SMR estimates in every context with a valid instrument, presented as the odds ratio (OR) for ADHD per standard deviation (SD) increase in genetically predicted expression or protein with its corresponding 95% confidence interval (CI), colored by data layer. The x-axis is on a log scale. **(c)** Prenatal cortex isoQTLs for the eight *LSM6* transcripts with data (Wen et al. 2024). Left: transcript structures (Ensembl GRCh38), colored by transcript type. Tall blocks are coding sequence, and the dashed line marks the ADHD lead variant. Middle: effect of the ADHD risk allele at the ADHD lead on each transcript shown as the prenatal isoQTL slope with corresponding 95% CIs. Filled points denote transcripts that colocalize with ADHD. Right: colocalization PP.H4, bolded above 0.75. DLPFC, dorsolateral prefrontal cortex; SMR, summary-data-based Mendelian Randomization; isoQTLs, isoform QTLs

**Figure 5.**
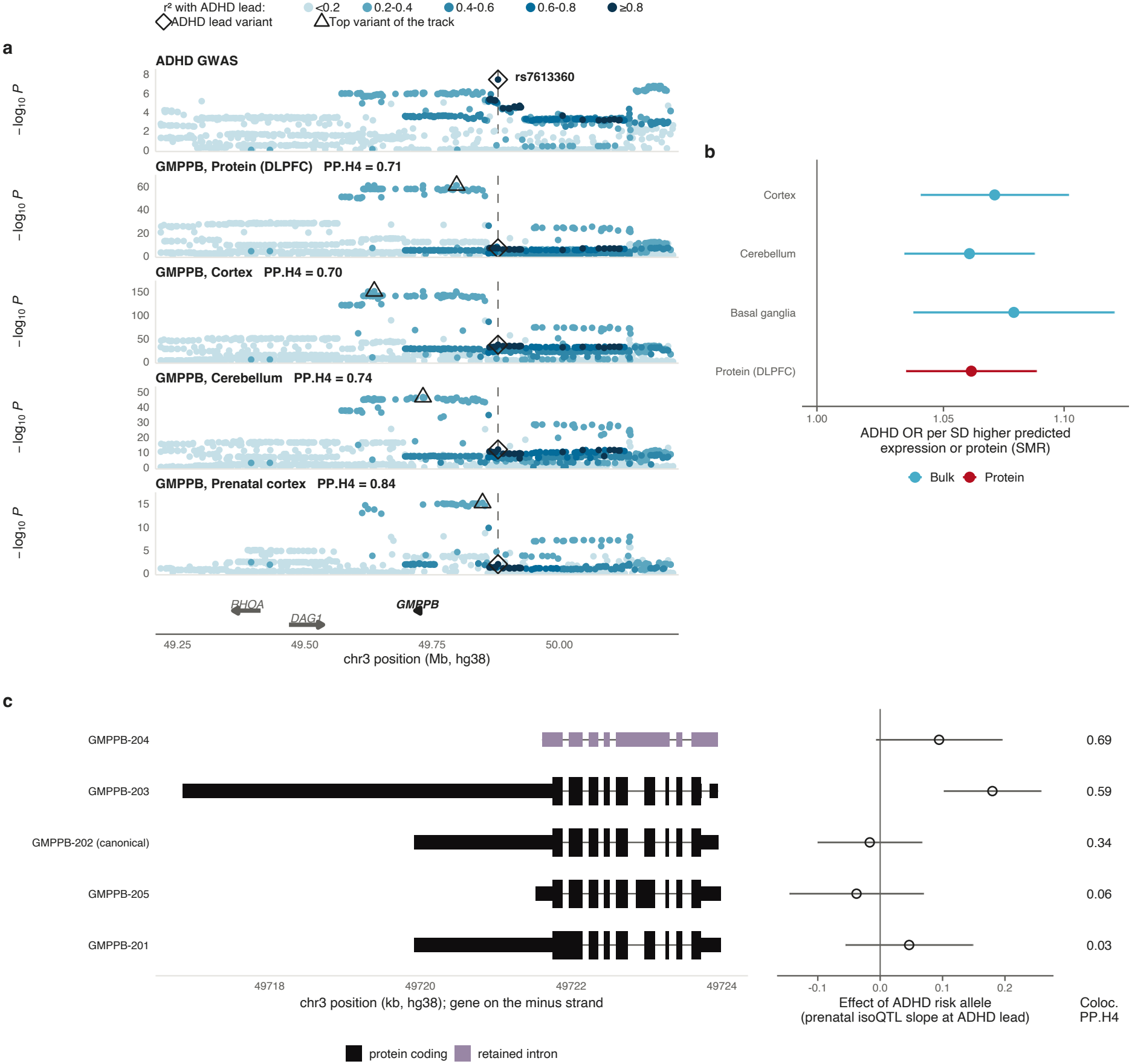
*GMPPB* at 3p21. **(a)** Regional association for ADHD and for *GMPPB* expression or protein in DLPFC protein, bulk cortex, bulk cerebellum, and prenatal cortex (chr3:49.22–50.22 Mb, hg38). Points are colored by r² with the ADHD lead variant rs7613360 (diamond; dashed line). The triangle marks the strongest variant in each track. Track titles denote the colocalization PP.H4. QTL tracks show the variants present in both the QTL data and the ADHD GWAS, which are the variants entering colocalization. **(b)** SMR estimates in every context with a valid instrument, presented as the odds ratio for ADHD per standard deviation increase in genetically predicted expression or protein with its corresponding 95% confidence interval (CI), colored by data layer. The x-axis is on a log scale. **(c)** Prenatal cortex isoform QTLs for the five GMPPB transcripts with data (Wen et al. 2024). Left: transcript structures (Ensembl GRCh38; minus strand), colored by transcript type. The ADHD lead variant lies 155 kb upstream of *GMPPB*. Middle: effect of the ADHD risk allele at the ADHD lead on each transcript shown as the prenatal isoQTL slope with corresponding 95% CIs. No transcript colocalizes. Right: colocalization PP.H4. DLPFC, dorsolateral prefrontal cortex; SMR, summary-data-based Mendelian Randomization; isoQTLs, isoform QTLs

For *ARTN*, SMR and colocalization disagreed (Supplementary Figure 7). SMR was significant and passed HEIDI in bulk cortex, Ast, Ex, and Oli (OR per SD 1.10-1.18), where colocalization indicated distinct causal variants, and failed HEIDI in cerebellum (P=0.0055), where *ARTN* colocalized. SMR uses the strongest cis-eQTL as its instrument, and for *ARTN* this variant (43.86-43.93 Mb, near the gene) is separate from the cerebellar eQTL that colocalizes with ADHD (1:43,605,550, ∼330 kb from *ARTN*, r²=0.95 with the ADHD lead variant). Therefore, failure of HEIDI in cerebellum is expected, because the two cerebellar eQTLs likely reflect partial LD within the HEIDI window and therefore is not evidence of no colocalization at the 43.61 Mb signal.

### Colocalization with prenatal cortex QTLs

To test whether the effects of ADHD risk variants on gene expression that we observed in adult brain are present during prenatal brain development, we colocalized ADHD with eQTLs and isoQTLs from prenatal cortex for every gene within the 14 loci. Of 712 locus-gene pairs tested in prenatal cortex, four colocalized with ADHD: *LSM6* (PP.H4=0.91), an unannotated gene at the *LSM6* locus (ENSG00000279845; PP.H4=0.90), *XRN2* (0.86), and *GMPPB* (0.84) (Figure 3; Supplementary Table 6). For *LSM6*, the prenatal lead variant was the ADHD lead variant (rs6537401), and the ADHD risk allele was associated with higher prenatal *LSM6* expression, in the same direction as in adult brain. *ARTN* (PP.H4=0.03) and *TMEM182* (0.03) did not colocalize in prenatal cortex.

For *XRN2* and *GMPPB*, the prenatal lead variant was in moderate or weak LD with the ADHD lead. The *XRN2* prenatal lead (rs809220) had r²=0.62 with the ADHD lead and was not in the ADHD credible set (Extended Data Figure 5), and the *GMPPB* prenatal lead had r²=0.26. *XRN2* did not colocalize in any adult context, and in bulk cortex its eQTL and the ADHD signal had distinct causal variants (PP.H3=0.98), indicating *XRN2* evidence is specific to the prenatal brain.

We colocalized ADHD with prenatal isoQTLs for genes that were significant in INTACT (*LSM6*, *GMPPB*, *ARTN*, and *TMEM182*) and genes that colocalized in prenatal cortex at the gene level (*LSM6*, *GMPPB*, and *XRN2*; ENSG00000279845 had no isoQTL data). This resulted in testing 26 transcripts across five genes. At the isoform level, three *LSM6* transcripts colocalized with ADHD (LSM6-201, PP.H4=0.93; LSM6-207, 0.85; LSM6-202, 0.80) (Figure 4c; Supplementary Table 7). The ADHD risk allele was associated with higher LSM6-201 (isoQTL β=0.69 per risk allele; 95% CI: 0.59, 0.79) and LSM6-207 (β=0.35, 95% CI: 0.27, 0.43) and lower LSM6-202 (β=-0.36, 95% CI: −0.44, −0.27). LSM6-201 and LSM6-202 encode the same protein and differ in their first exon and 3’ end. XRN2-201, the only *XRN2* transcript with isoQTL data, also colocalized (PP.H4=0.94). Two *GMPPB* transcripts showed suggestive evidence of colocalization (GMPPB-204, PP.H4=0.69; GMPPB-203, 0.59). The ADHD risk allele was associated with higher GMPPB-203 (β=0.18, 95% CI: 0.10, 0.26), but not GMPPB-204 (β=0.09, 95% CI: −0.01, 0.20) (Figure 5c).

### Prioritization at the 1p34 locus to *ARTN*

The 1p34 locus contained 20 of the 42 discovery genes (Figure 6). Twelve remained significant after GIFT conditioning in at least one context, and only *ARTN* colocalized with ADHD (cerebellum PP.H4 =0.97) and was significant in INTACT. The highest PP.H4 among the other 19 genes was 0.36, for *PTPRF*. The ADHD credible set contained about 20 variants, none with a posterior inclusion probability above 0.10. The colocalizing cerebellar eQTL lies under the ADHD association peak, within *PTPRF* and about 330 kb from *ARTN*, and is separate from the strongest cerebellar eQTL near the gene. The ADHD lead variant in our colocalization window (rs3001723) differs from the lead reported by Demontis et al. (rs549845).

**Figure 6.**
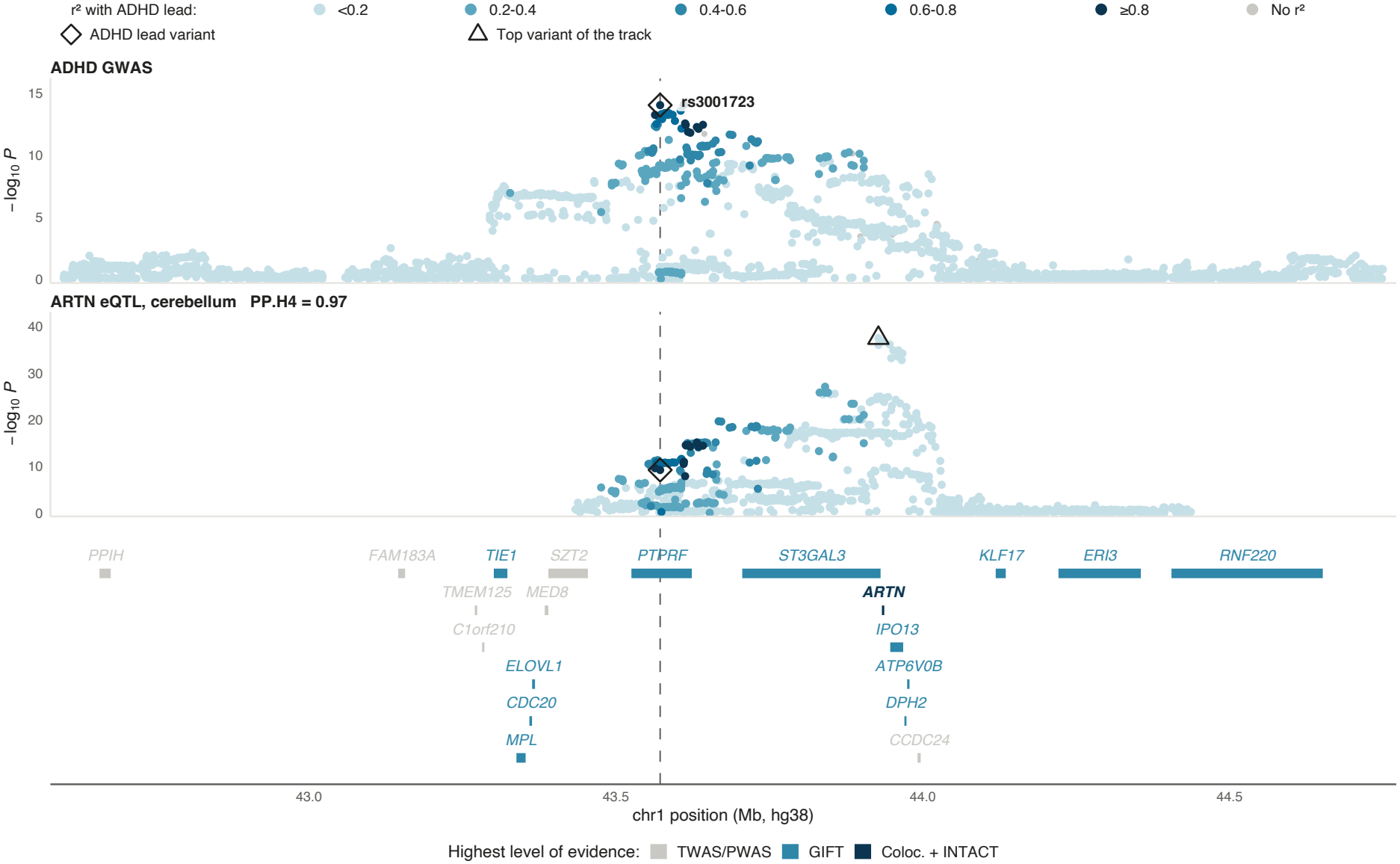
Colocalization prioritizes *ARTN* at the 1p34 locus. **(Top)** ADHD GWAS association across chr1:42.60–44.75 Mb (hg38). **(Middle)** Association of variants with *ARTN* expression in bulk cerebellum (MetaBrain eQTLs). *ARTN* eQTL associations were tested only within the colocalization window around *ARTN* (43.43-44.44 Mb). In both tracks, points are colored by r² with the ADHD lead variant rs3001723 (1:43,572,014; diamond; dashed line); variants not in the reference panel are gray. The triangle marks the strongest cerebellar eQTL variant. **(Bottom)** The 20 genes at this locus that were significant in bulk TWAS, snTWAS, or PWAS, colored by the highest level of supporting evidence each reached: TWAS/PWAS, significant in bulk TWAS, snTWAS, or PWAS discovery only (gray); GIFT, significant in GIFT fine-mapping conditional on all genes in its LD block in at least one context (blue); Coloc. + INTACT, colocalized with ADHD (PP.H4 > 0.75) and significant in INTACT (dark blue). Twelve genes were significant in GIFT. *ARTN* was not significant in GIFT, but it was the only gene that colocalized with ADHD and was significant in INTACT (cerebellum PP.H4=0.97). *TMEM125*, *PPIH*, *C1orf210*, and *FAM183A* lie in the adjacent LD block, which contains no genome-wide significant variant, and were not fine-mapped. The colocalizing cerebellar eQTL lies under the ADHD association peak, within *PTPRF*, and about 330 kb from *ARTN*, and is separate from the strongest cerebellar eQTL near the gene.

### Functional enrichment

We tested the 42 discovery genes that were significant in the bulk TWAS, snTWAS, or PWAS for over-representation in GO biological process and Reactome gene sets. No gene set was significant after FDR correction. The strongest enrichment was for regulation of synapse organization (FDR q=0.051) and regulation of synapse structure or activity (FDR q=0.051) and involved 6 genes from 5 independent loci: *MEF2C*, *CDC20*, *DAG1*, *BDNF*, *SNCA*, and *RHOA* (Supplementary Table 8).

### Prioritized genes and comparison with previous studies of the same GWAS

Combining fine-mapping, colocalization, INTACT, SMR, and prenatal colocalization prioritized five genes: *LSM6*, *GMPPB*, *ARTN*, and *TMEM182*, which were significant in INTACT, and XRN2, which colocalized with ADHD only in prenatal cortex (Supplementary Table 9; Figure 1b; Figure 3). Our study adds evidence for each gene beyond previous TWAS, PWAS, and MR studies of the same GWAS, in which cell-type evidence came only from MR (Supplementary Table 9). For LSM6, we found a cell-type TWAS association in OPCs, colocalization in basal ganglia, cerebellum, and three DLPFC cell types (Ast, Ex, and Oli) and of three LSM6 isoforms in prenatal cortex, and INTACT support in eight contexts (bulk cortex, basal ganglia, cerebellum, DLPFC protein, Ast, Ex, Oli, and OPCs). For *GMPPB*, which has been previously linked to ADHD by bulk brain TWAS, brain PWAS, and MR, we found INTACT support in DLPFC protein, bulk cortex, and basal ganglia and colocalization in prenatal brain. For *ARTN*, previously associated only in frontal cortex without colocalization, we found cell-type TWAS associations in Ast, Ex, and Oli and colocalization and INTACT support in cerebellum. For *TMEM182*, which lies outside the genome-wide significant loci of Demontis et al. and is a novel finding, we identified a cell-type TWAS association, colocalization, and INTACT support in Ex. For *XRN2*, which has previously been associated with ADHD in bulk cortex, we found colocalization in prenatal brain at the gene and canonical-transcript level.

## Discussion

In this multi-omic study of ADHD, we integrated the most recent ADHD GWAS with genetically predicted gene expression in three adult brain regions (cortex, cerebellum, basal ganglia) and six DLPFC cell types along with genetically predicted DLPFC protein abundance. We followed up each association with fine-mapping, colocalization, and causal inference methods in adult and prenatal brain. We identified 42 genes at 14 loci whose genetically predicted expression or protein abundance was associated with ADHD in at least one of ten contexts. Fine-mapping retained 24 of these genes in at least one context, and 10 genes were in LD blocks without a genome-wide significant variant and were not fine-mapped. Only four genes (*LSM6*, *GMPPB*, *ARTN*, and *TMEM182*) were also significant in INTACT, which combines colocalization and association evidence, and a fifth gene, *XRN2*, colocalized with ADHD only in prenatal brain.

These five genes form our prioritized set. We found the most robust evidence for *LSM6* and *GMPPB*. Higher genetically predicted *LSM6* expression or protein abundance was associated with higher ADHD risk across bulk tissues, cell types, and protein, and the ADHD risk allele was also associated with *LSM6* expression and isoform usage in prenatal brain. *GMPPB* showed similar evidence for protein abundance and bulk cortex expression and colocalized with ADHD in prenatal brain. Taken together, these findings indicate that integrating multiple molecular layers and developmental stages can narrow the many genes implicated by TWAS to a small number of candidates with genetic signals shared across contexts.

Several of our prioritized genes have been reported in previous studies of the same ADHD GWAS. Demontis et al. identified *LSM6* through gene-based analysis and bulk cortex TWAS, and in their adult isoform-level TWAS, *LSM6* transcripts were also associated with ADHD^4^. *LSM6* was also the top gene in a TWAS of prenatal brain expression^11^, *LSM6* and *GMPPB* were associated with ADHD in brain PWAS and MR studies^20–23,51^, and *LSM6* was associated with ADHD in MR studies using single-nucleus eQTLs^17–19^. By contrast, several genes reported in the earlier TWAS and PWAS of this GWAS were not supported in our follow-up analyses. Of the 15 genes significant in the DLPFC TWAS of Demontis et al., five were among our 42 genes (*LSM6*, *MED8*, *KIZ*, *ELOVL1*, and *HYAL3*)^4^. Apart from *LSM6*, none colocalized with ADHD in any adult context, and their eQTL and ADHD signals had distinct causal variants in bulk cortex. *MED8* and *HYAL3* did not survive fine-mapping in any context, whereas *ELOVL1* remained significant in inhibitory neurons and OPCs. *KIZ* remained significant in bulk cortex, but it could not be fully separated from *XRN2*. Of the other proteins reported in brain PWAS and MR studies^20,21^ *ICA1L*, *CISD2*, and *NAA80* were not significant in our analyses and HYI had no prediction model in any context. *TIE1*, which was associated with ADHD through CSF and plasma protein^20,21^, was significant in our bulk cortex and cerebellum TWAS and in Ast and In, but its QTL and ADHD signals had distinct causal variants each and did not colocalize. Most previous studies examined one or two molecular layers in adult brain and the majority did not fine-map loci with multiple significant genes^17–21,23,51^, so some of the genes previously reported may be associated with ADHD through LD with a nearby causal gene.

*LSM6* was supported by the most robust evidence across molecular layers. *LSM6* colocalized with ADHD in seven adult contexts, including all three bulk tissues, three cortical cell types (Ast, Ex, and Oli), and DLPFC protein, was significant in INTACT in eight contexts, and higher genetically predicted *LSM6* expression or protein abundance was associated with higher ADHD risk in each colocalized context (OR per SD 1.10-1.17). Colocalization of LSM6 with ADHD has been reported in bulk cortex, DLPFC protein, and prenatal brain^11,21,23,51^, and we extended it to basal ganglia, cerebellum, three DLPFC cell types, and three LSM6 isoforms in the prenatal brain ^4,19,21,52^. ADHD also colocalized with an unannotated transcript at this locus in prenatal brain, but the colocalization of *LSM6* protein abundance with ADHD supports *LSM6* itself as a likely effector gene.

In prenatal brain, the ADHD risk allele was associated with higher expression of LSM6-201 and lower expression of LSM6-202, which encode the same protein, and both isoQTLs colocalized with ADHD. Demontis et al. observed the same pattern in adult DLPFC, suggesting that the risk allele shifts LSM6 transcript usage toward LSM6-201 in both prenatal and adult brain. A third transcript, LSM6-207, which is annotated for nonsense-mediated decay, also colocalized with ADHD in prenatal brain but was not tested in the adult data. Transcripts encoding the same protein can differ substantially in translation efficiency^53^. This shift may increase *LSM6* protein output, consistent with our finding of a positive association between *LSM6* protein abundance and ADHD risk. However, this remains to be experimentally tested. *LSM6* is a subunit of the nuclear LSm2-8 complex, which binds U6 small nuclear RNA, and the cytoplasmic LSm1-7 complex, which localizes with mRNA decay factors^54,55^. Future studies are needed to determine how *LSM6* isoform usage affects RNA processing in the developing brain and contributes to genetic risk for ADHD and other neuropsychiatric disorders.

*GMPPB* was identified only in the PWAS, and higher genetically predicted *GMPPB* protein abundance and bulk cortex expression were associated with higher ADHD risk (OR per SD 1.06-1.08). This is consistent with previous brain PWAS and Mendelian Randomization studies of ADHD^20,21,23^, and with studies of depression, bipolar disorder, and PTSD^23,56,57^, suggesting that *GMPPB* may contribute to genetic risk shared across psychiatric disorders. In adult brain, *GMPPB* showed only suggestive colocalization with ADHD, likely because the ADHD signal at 3p21 spans a broad LD region containing several genes. A previous study argued that *GMPPB* is less likely to be causally involved in ADHD because it is expressed mainly in adulthood^17^. In our study, however, *GMPPB* colocalized with ADHD in the prenatal brain, although the prenatal lead variant was in weak LD with the ADHD lead variant (r²=0.26). Nevertheless, this suggests that genetic regulation of *GMPPB* may also be relevant during brain development. *GMPPB* produces the GDP-mannose required for O-mannosylation of dystroglycan, which is needed for neuronal migration and the formation of some inhibitory synapses^58,59^. Future studies should investigate how *GMPPB* influences ADHD risk through dystroglycan glycosylation in the developing brain.

The 1p34 locus contained 20 of the 42 significant genes. Fine-mapping retained 12 of these genes in at least one context, but not *ARTN*, whose predicted expression was highly correlated with that of neighboring genes. Nevertheless, colocalization further narrowed the locus to *ARTN*, which colocalized with ADHD in adult cerebellum and was significant in INTACT. In previous studies of the same GWAS, *ARTN* was prioritized at the locus by FUMA gene mapping^4^, and it was associated with ADHD in a TWAS of frontal cortex, but without evidence of colocalization^21^. In this study, higher genetically predicted *ARTN* expression was associated with higher ADHD risk in SMR. However, HEIDI rejected a single shared variant in cerebellum because the strongest *ARTN* eQTL lies near the gene and is separate from the cerebellar eQTL that colocalizes with ADHD. *ARTN* encodes artemin, a GDNF family ligand that signals through GFRα3 and RET and is required for the development of sympathetic neurons^60,61^. Other genes at 1p34 did not colocalize with ADHD in our data. The ADHD signal at 1p34 is spread across about 20 correlated variants, which limits the power of colocalization. Our analyses nonetheless narrowed the 20 genes at this locus to 12 that fine-mapped across contexts and to *ARTN*, the only gene that colocalized with ADHD in cerebellum.

We also found evidence for two genes in single contexts. *XRN2* colocalized with ADHD in prenatal cortex at both the gene level and for its canonical transcript, but not in any adult context, and in adult cortex its eQTL and the ADHD signal had distinct causal variants. In bulk cortex, *XRN2* remained significant after fine-mapping but could not be fully separated from the neighboring gene *KIZ* in the P0.001 and P0.05 prediction models. The prenatal lead variant was in moderate LD with the ADHD lead variant (r²=0.62) and was not in the ADHD credible set. *XRN2* is the named candidate at the 20p11 ADHD locus^4^ and encodes the main nuclear 5’ to 3’ exoribonuclease, which degrades RNA and terminates transcription by RNA polymerase II^62^. Our results suggest that genetic regulation of *XRN2* relevant to ADHD may be most pronounced during prenatal development, although larger prenatal QTL references are needed to confirm this. *TMEM182* colocalized with ADHD in excitatory neurons, and higher genetically predicted *TMEM182* expression was associated with lower ADHD risk (OR=0.87). *TMEM182* is most abundant in muscle and adipose tissue, with the highest protein levels in heart and skeletal muscle among mouse organs^63^, and its function in the brain has not been studied.

Five of the 42 discovery genes fell outside the loci reported by Demontis et al.^4^: *TMEM182*, identified in excitatory neurons, and *SNCA*, *PITPNM2*, *ELFN1*, and *SPATS2*, identified only in the PWAS. *TMEM182* was further supported by colocalization and INTACT. Two of the PWAS-only genes have previously been linked to ADHD-related biology. *Elfn1*-mutant mice have shown hyperactivity, which was reduced in response to amphetamine^64^. Another study suggested that alpha-synuclein, encoded by *SNCA*, may modulate the function of the dopamine transporter and contribute to ADHD etiology^65^. None of the four PWAS-only proteins colocalized with ADHD and therefore these associations need replication in an independent GWAS.

Our results demonstrate how each molecular layer contributed to gene prioritization for ADHD. Of the 10 proteins identified in the PWAS, seven were not significant in the bulk TWAS or snTWAS, which is consistent with evidence that genetic effects on protein abundance are not fully captured at the transcript level. *GMPPB*, one of the two genes with the most robust evidence, was identified only in the PWAS, and *LSM6* was identified in the PWAS and in OPCs but not in the bulk TWAS, despite colocalizing with ADHD in all three bulk tissues. The snTWAS identified 17 genes, including *TMEM182*, which was identified only in excitatory neurons. These results highlight the importance of combining association tests across molecular layers with fine-mapping and colocalization, rather than relying on association results from a single layer.

This study has several strengths. We integrated genetically predicted expression in three brain regions and six DLPFC cell types along with genetically predicted DLPFC protein abundance, used well-powered summary-level eQTL data from MetaBrain for the bulk tissues, and followed up every significant gene with fine-mapping, colocalization, INTACT, and SMR. We also tested whether the regulatory effects identified in adult brain were present in prenatal brain at both the gene and isoform level. To our knowledge, this is the first study of ADHD to integrate these brain regions, cell types, protein and developmental stages, and to extensively follow up each significant gene with fine-mapping, colocalization, and causal inference methods.

Despite its strengths, our study has a few limitations. First, the ADHD GWAS and QTL references were limited to individuals of European ancestry. GWAS participants are predominantly of European ancestry, and expression prediction models trained in European-ancestry samples transfer poorly to other ancestries^66^, which limits the generalizability of our findings. Second, the cell-type and protein QTLs were derived from the DLPFC tissues of postmortem brains of ROSMAP donors, who were older adults (mean age at death of 89 years) and frequently exhibited neuropathology^12,29^, so these QTLs may not necessarily reflect regulatory effects in younger brains. Third, the prenatal QTLs were derived from postmortem tissue sampled largely in the first and second trimesters of pregnancy^24^ and may not capture regulatory effects later in gestation or brain development. The prenatal isoQTLs also combined individuals of all ancestries, whereas the GWAS was limited to individuals of European ancestry, which may affect colocalization because of differences in LD. Additionally, prenatal QTLs were not available separately for cerebellum or basal ganglia, so the absence of prenatal colocalization for *ARTN* does not rule out a developmental effect in cerebellum. Next, GIFT can condition only on genes with a prediction model in a given context, so a gene retained by GIFT may still show an association due to LD with a causal gene without a model^45^. In addition, conditioning on many correlated genes reduces power in gene-dense regions such as 1p34, where GIFT could not resolve *ARTN* from its neighbors. Further, neither xWAS nor SMR can distinguish a causal effect from pleiotropy^48^. Finally, our study used the same GWAS as previous TWAS and PWAS of ADHD, so overlap with their findings reflects consistency rather than independent replication and replicating our gene-level associations will require an independent or larger ADHD GWAS.

In conclusion, by integrating bulk tissue, cell type, protein, and prenatal brain data with fine-mapping, colocalization, and causal inference methods, this study moved from a large set of ADHD-associated genes to a small number of candidates with consistent evidence across molecular layers and developmental stages. Our findings implicate *LSM6* and *GMPPB*, genes involved in RNA processing and protein glycosylation, and suggest that some ADHD risk variants act on gene regulation as early as prenatal brain development. More broadly, these results highlight the value of integrating multiple molecular layers and developmental periods to prioritize genes at GWAS loci, an approach that can be extended to other neurodevelopmental and psychiatric disorders. Given the increasing prevalence of ADHD and its long-term consequences for school performance and productivity in adulthood, identifying the genes and developmental periods through which genetic risk acts may inform future research on early identification and treatment. Future studies with larger and more diverse GWAS and QTL references, together with functional studies, are needed to confirm these candidates and clarify their roles in brain development.

## Acknowledgements

This work was supported by National Institutes of Health grant awards RF1AG071170 (QD, MPE), R35GM161732 (JY), R01AG089703 (JY), and R01AG098817 (MPE, JY). SA was supported by the National Institute of Environmental Health Sciences (T32ES012870) and (F31ES037540). The NIH had no further role in study design; in the collection, analysis and interpretation of data; in the writing of the report; and in the decision to submit the paper for publication. The content is solely the responsibility of the authors and does not necessarily represent the official views of the NIH. This manuscript is subject to the NIH Public Access Policy. Through acceptance of this federal funding, NIH has been given a right to make this manuscript publicly available in PubMed Central upon the Official Date of Publication, as defined by NIH.

We would like to thank all research participants for making this work possible.

## Data Availability

All data produced in the present study are contained in the manuscript. Full genome-wide TWAS, snTWAS, and PWAS results for all genes tested will be made publicly available online upon publication. This study used existing data from the following sources: ADHD GWAS summary statistics from the Psychiatric Genomics Consortium (https://www.med.unc.edu/pgc/download-results/); MetaBrain eQTL summary statistics (https://www.metabrain.nl); ROSMAP resources, which can be requested at https://www.radc.rush.edu and https://www.synapse.org, with single-nucleus RNA-seq, TMT proteomics, and whole-genome sequencing data available from Synapse (syn3219045) with approved access; cell-type-specific cis-eQTL and cis-pQTL prediction weights, publicly available through Synapse (https://doi.org/10.7303/syn74009946); GTEx v8 data from dbGaP (phs000424.v8.p2); and prenatal cortex eQTL summary statistics (https://zenodo.org/records/12729266).

The following are web resources for the study:

OTTERS R package: https://github.com/daiqile96/OTTERS; coloc R package: https://chr1swallace.github.io/coloc/index.html GIFT R package: https://github.com/yuanzhongshang/GIFT; clusterProfiler R package: https://bioconductor.org/packages/release/bioc/html/clusterProfiler.html; TIGAR: https://github.com/yanglab-emory/TIGAR; ACAT: https://github.com/yaowuliu/ACAT; INTACT R package: https://bioconductor.org/packages/INTACT; SMR and HEIDI: https://yanglab.westlake.edu.cn/software/smr/;

