## Extended Data Figures for "An integrated multi-omic study of attention-deficit/hyperactivity disorder across brain regions, cell types, and protein in the adult and prenatal brain"

Sarina Abrishamcar^1^, Qile Dai^2^, Qiang Liu^2,3^, Jingjing Yang^3^, Anke Hüls^1,2,4^, Michael P. Epstein^3^

^1^Department of Epidemiology, Rollins School of Public Health, Emory University, Atlanta, GA

^2^Department of Biostatistics and Bioinformatics, Rollins School of Public Health, Emory University, Atlanta, GA

^3^Center for Computational and Quantitative Genetics, Department of Human Genetics, Emory University School of Medicine, Atlanta, GA, USA

^4^Gangarosa Department of Environmental Health, Rollins School of Public Health, Emory University, Atlanta, GA

Corresponding author: Michael P. Epstein

615 Michael Street

Suite 305L

Atlanta, GA 30322

404-712-8289

[mpepste@emory.edu](mailto:mpepste@emory.edu)

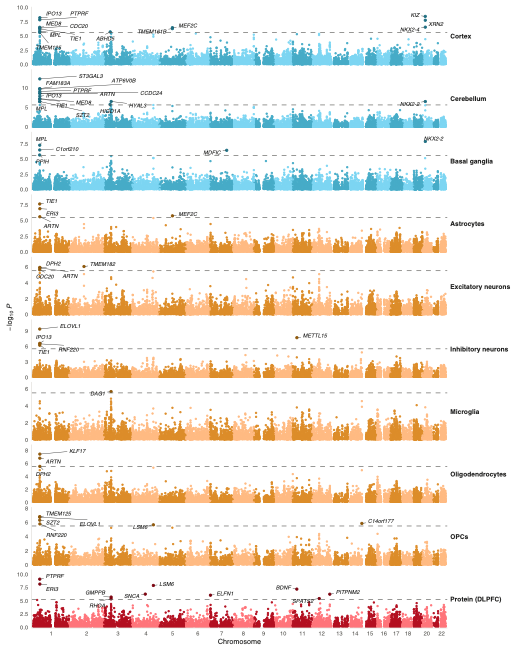

**Extended Data Fig. 1. Manhattan plots for the bulk TWAS, snTWAS, and PWAS**. Gene-level association with ADHD for every gene tested in each of ten contexts (rows): bulk cortex, cerebellum, and basal ganglia (TWAS; blue), six cortical cell types (snTWAS; orange) and dorsolateral prefrontal cortex protein (PWAS; red). The y-axis shows -log10 P of the ACAT-combined test. Dashed lines mark the Bonferroni threshold for each context and significant genes are labeled.

OPCs, oligodendrocyte precursor cells; DLPFC, dorsolateral prefrontal cortex

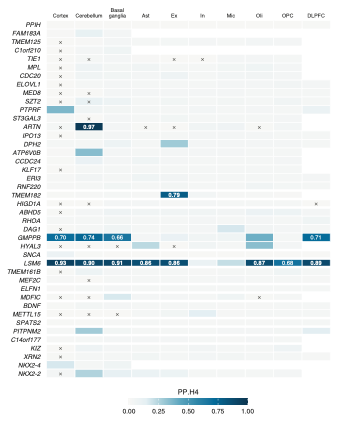

**Extended Data Fig. 2.** **Colocalization of ADHD with expression and protein QTLs for the 42 significant discovery genes.** Posterior probability that ADHD and the gene’s expression or protein share a causal variant (PP.H4) for each gene (rows) in each adult context in which it was tested (columns). Values of 0.5 and above are denoted and values above 0.75 are in bold; × marks distinct causal variants (PP.H3 > 0.75). Blank cells: not tested. Colocalization used SuSiE where credible sets were identified for both traits, and single-variant colocalization otherwise (prior p12 = 5 × 10⁻⁶).

Ast, astrocytes; Ex, excitatory neurons; In, inhibitory neurons; Mic, microglia; Oli, oligodendrocytes; OPCs, oligodendrocyte precursor cells; DLPFC, dorsolateral prefrontal cortex

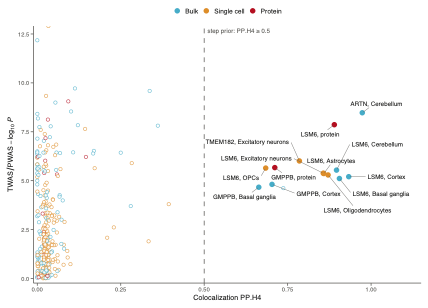

**Extended Data Fig. 3.** INTACT integration of colocalization and association evidence. For all 384 gene-context pairs, colocalization PP.H4 (x-axis) against the TWAS or PWAS association in the same context (y-axis, −log_10_ P), colored by data layer. Under the step prior, INTACT gives prior support to a pair only when PP.H4 ≥ 0.5 (dashed line) and then weighs it by the strength of the association. Filled, labeled points are significant at a Bayesian false discovery rate of 5%; open points are not significant.

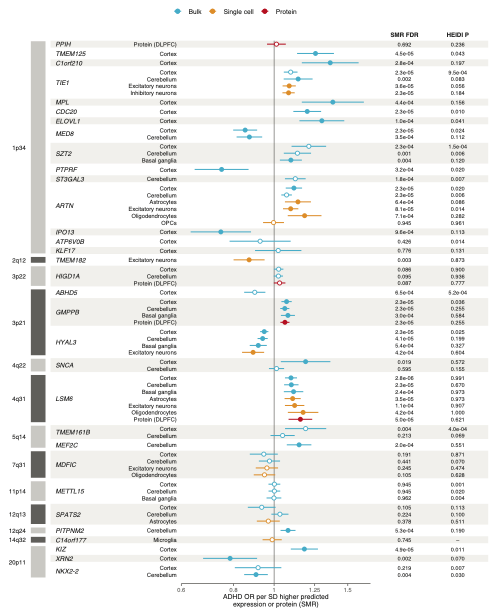

**Extended Data Fig. 4.** SMR for all gene-context pairs with a valid instrument. Odds ratio for ADHD per standard deviation increase in genetically predicted expression or protein (95% confidence interval) for the 67 gene-context pairs (32 genes) with a cis-QTL instrument at P < 1 × 10⁻⁵. Rows are grouped by gene in genome order and by locus, and colored by data layer. Filled points: SMR false discovery rate below 5% and HEIDI test passed; open points: not significant or HEIDI test failed. The right columns give the SMR false discovery rate and the HEIDI P-value; HEIDI P < 0.01 is evidence that the association was explained by linkage rather than a shared causal variant. One gene (*C14orf177*) was not tested by HEIDI because it had fewer than three instruments.

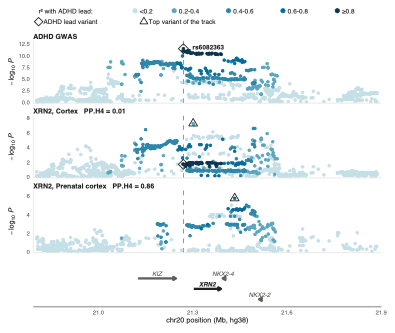

**Extended Data Fig. 5.** *XRN2* in adult and prenatal cortex. Regional association for ADHD (top) and for *XRN2* expression in adult bulk cortex (MetaBrain) and in prenatal cortex (Wen et al. 2024) (hg38). Points are colored by r² with the ADHD lead variant (rs6082363; diamond; dashed line). The triangle marks the strongest variant in each track. Track titles give the colocalization PP.H4. *XRN2* did not colocalize with ADHD in adult cortex, where the eQTL and ADHD signals had distinct causal variants (PP.H3 = 0.98), but colocalized in prenatal brain (PP.H4 = 0.86), where the shared signal is carried by variants at 21.43–21.48 Mb in moderate LD with the ADHD lead (strongest, rs809220; r² = 0.62). The canonical transcript XRN2-201, the only *XRN2* transcript with isoform QTL data, also colocalized (PP.H4 = 0.94).
