## Supplementary Figures for "An integrated multi-omic study of attention-deficit/hyperactivity disorder across brain regions, cell types, and protein in the adult and prenatal brain"

Sarina Abrishamcar^1^, Qile Dai^2^, Qiang Liu^2,3^, Jingjing Yang^3^, Anke Hüls^1,2,4^, Michael P. Epstein^3^

^1^Department of Epidemiology, Rollins School of Public Health, Emory University, Atlanta, GA

^2^Department of Biostatistics and Bioinformatics, Rollins School of Public Health, Emory University, Atlanta, GA

^3^Center for Computational and Quantitative Genetics, Department of Human Genetics, Emory University School of Medicine, Atlanta, GA, USA

^4^Gangarosa Department of Environmental Health, Rollins School of Public Health, Emory University, Atlanta, GA

Corresponding author: Michael P. Epstein

615 Michael Street

Suite 305L

Atlanta, GA 30322

404-712-8289

[mpepste@emory.edu](mailto:mpepste@emory.edu)

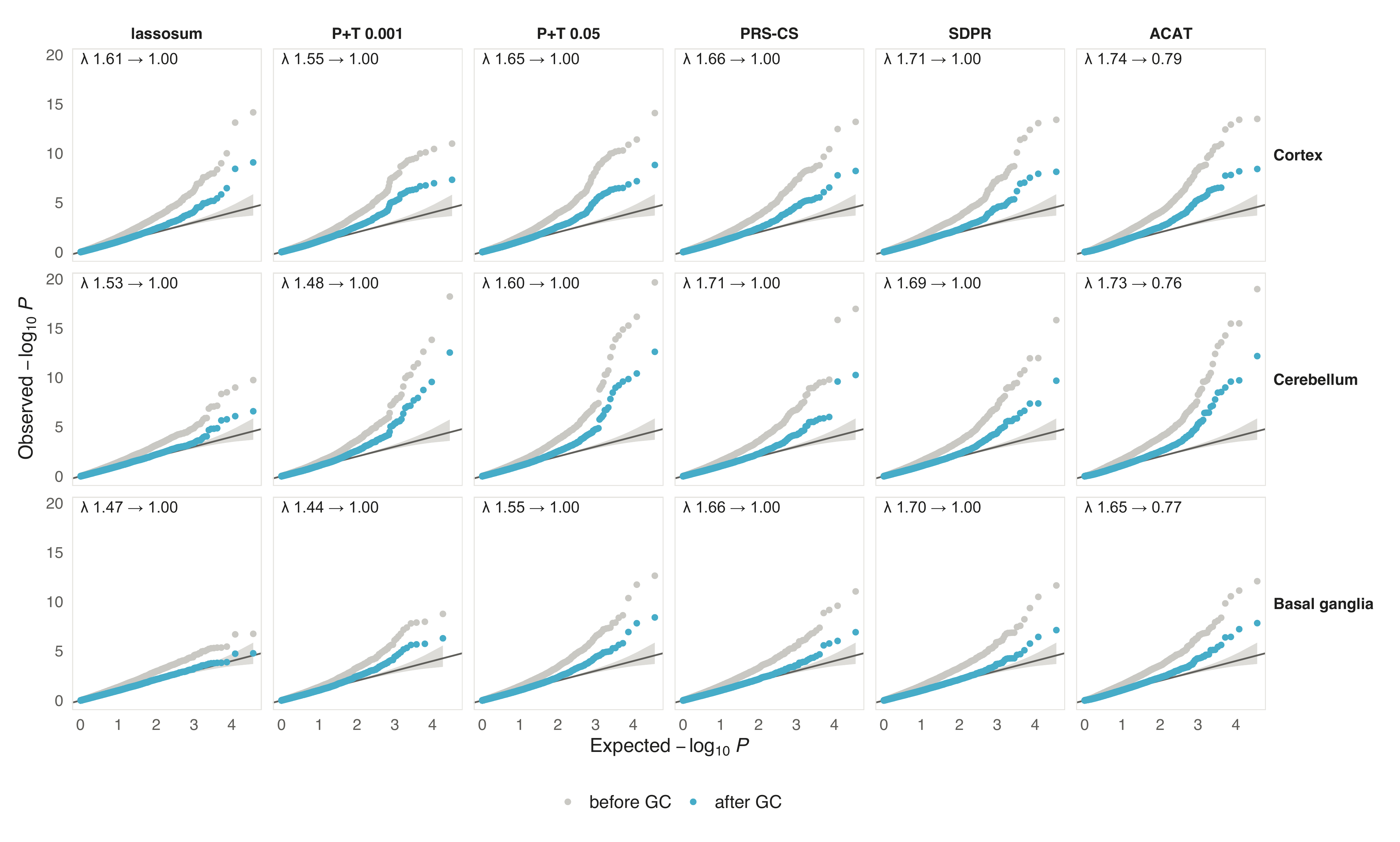

**Supplementary Fig. 1. Quantile-quantile plots for the bulk TWAS**. Observed against expected -log10 P for each tissue (rows: cortex, cerebellum, basal ganglia) and each OTTERS method (columns: lassosum, P+T with P-value thresholds of 0.001 and 0.05, PRS-CS, and SDPR) and their ACAT combination, before (gray) and after (blue) genomic control. For the ACAT combination, the corrected values are the ACAT of the genomic-control P-values of the five methods. Labels denote the genomic inflation factor (λ) before and after correction. The shaded band is the 95% interval expected under the null.

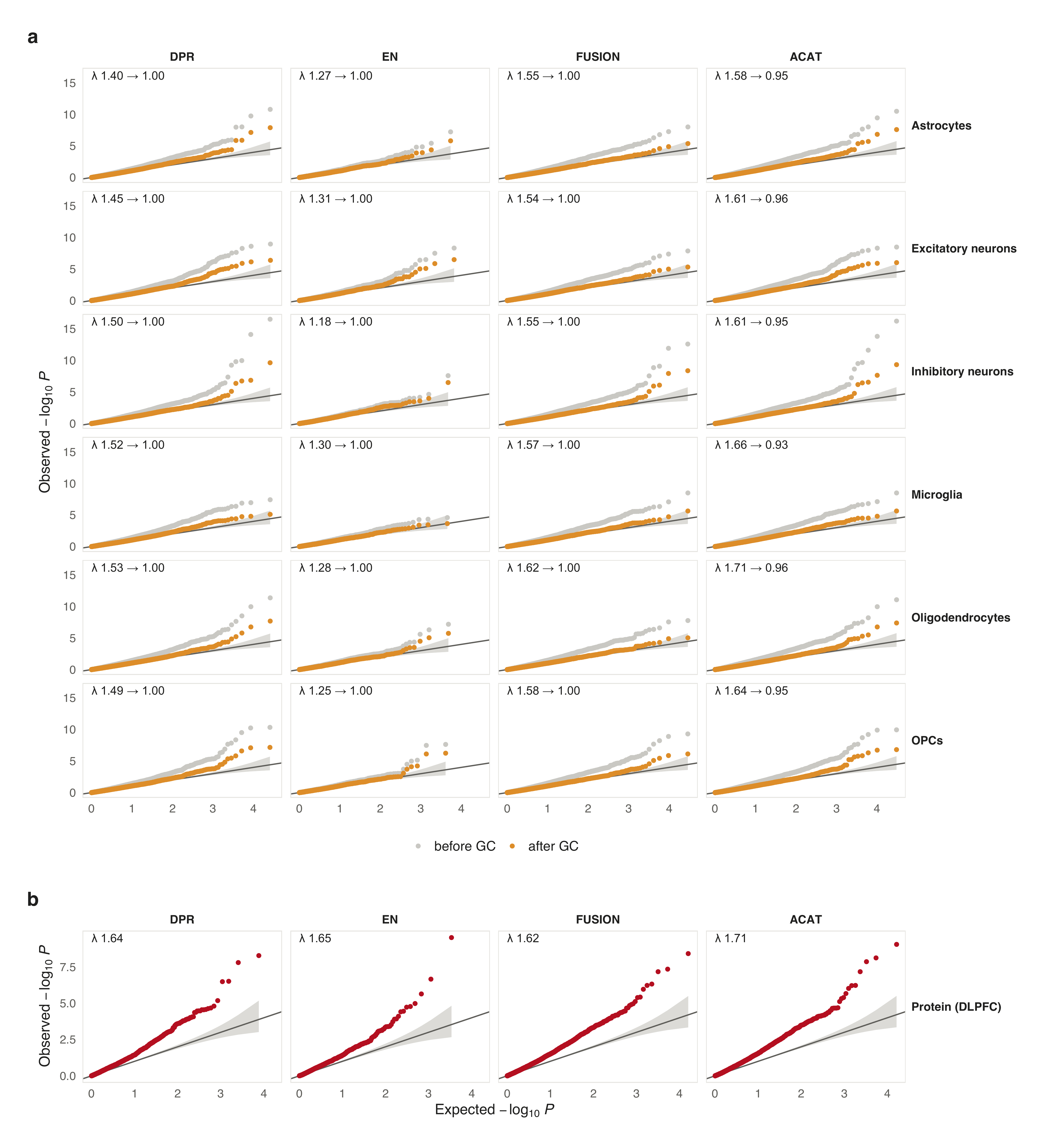

**Supplementary Fig. 2**. **Quantile-quantile plots for the snTWAS and PWAS.** (a) snTWAS in six cortical cell types (rows) for each prediction method (columns: DPR, elastic net (EN) and FUSION) and their ACAT combination, before (gray) and after (orange) genomic control. (b) PWAS in dorsolateral prefrontal cortex protein for the same methods; genomic control was not applied to the PWAS. Labels give the genomic inflation factor (λ), before and after correction for the snTWAS. The shaded band is the 95% interval expected under the null. OPCs, oligodendrocyte precursor cells.

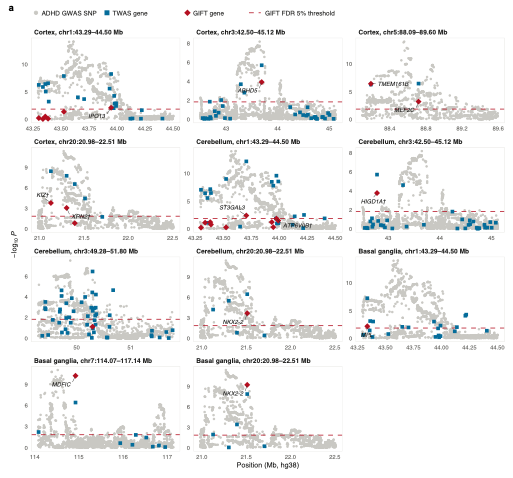

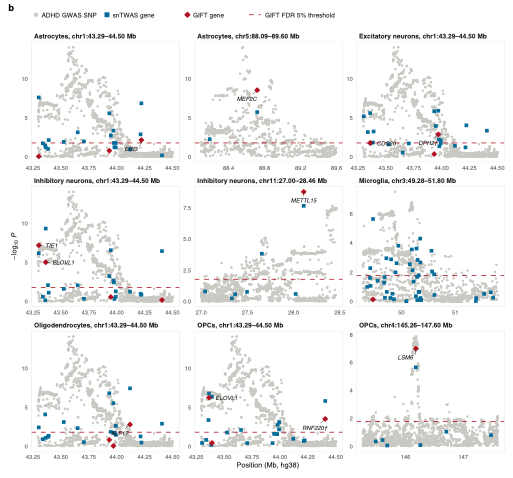

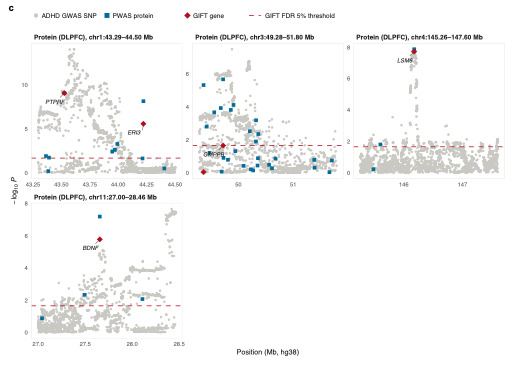

**Supplementary Fig. 3.** **GIFT fine-mapping of significant genes within LD blocks.** One panel per LD block and context for (a) the bulk TWAS, (b) the snTWAS and (c) the PWAS. Regions are approximately independent LD blocks that contain a genome-wide significant variant and at least one significant gene. Significant genes in LD blocks that did not contain a genome-wide significant variant were not fine-mapped. Gray circles: ADHD GWAS variants. Blue squares: TWAS or PWAS association for every gene tested in that context, at the gene start position. Red diamonds: GIFT P-values for the significant genes, conditional on all genes with a prediction model in the block and combined across prediction models with ACAT. The red dashed line marks GIFT significance at a false discovery rate of 5% within each data layer, and genes significant in GIFT are labeled. †, gene with near-identical predicted expression (r^2^ > 0.9) to a neighboring gene in at least one prediction model.

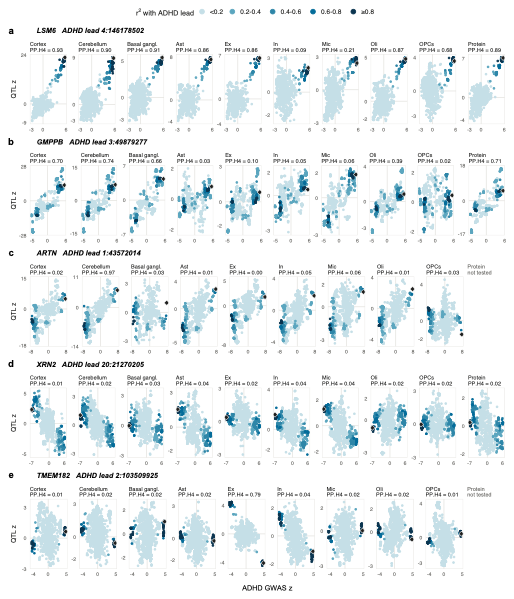

**Supplementary Fig. 4.** **ADHD GWAS against QTL z-scores for the five prioritized genes. Rows show (a) *LSM6*, (b) *GMPPB*, (c) *ARTN*, (d) *XRN2*, and (e) *TMEM182*, and columns show the ten adult contexts.** Columns labeled “not tested” mark contexts where the gene had no QTL data. Each point is a variant in the colocalization window, plotted by its ADHD GWAS z-score (x-axis) and its QTL z-score for the same allele (y-axis), and colored by r² with the ADHD lead variant (diamond). Variants falling along a single diagonal indicate a shared causal variant, whereas separate arms along each axis indicate distinct causal variants.

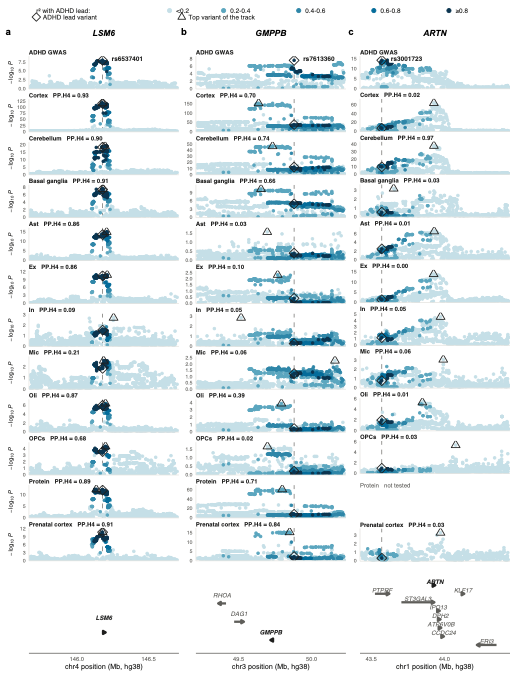

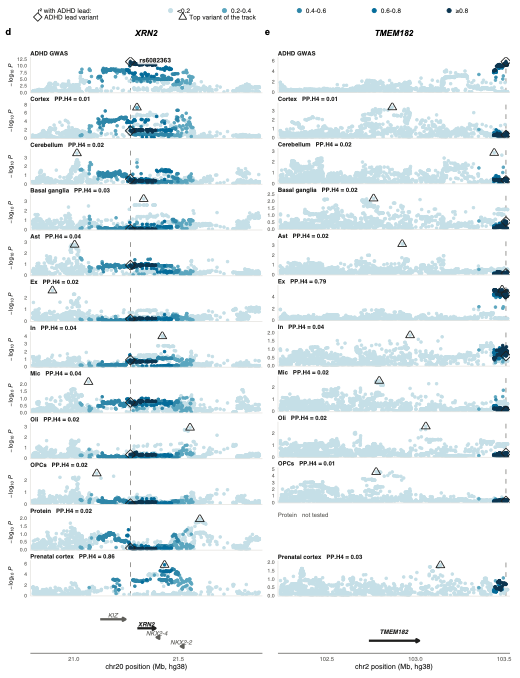
**Supplementary Fig. 5.** Regional association in every context for the five prioritized genes. **(a) *LSM6*, (b) *GMPPB*, (c) *ARTN*, (d) *XRN2*, and (e) *TMEM182.*** Regional association for ADHD (top), for the gene’s expression or protein in each adult context in which it was tested, and in prenatal cortex, where available (hg38). Points are colored by r² with the ADHD lead variant (diamond; dashed line). The triangle marks the strongest variant in each track. QTL tracks show the variants present in both the QTL data and the ADHD GWAS, which are the variants entering colocalization.

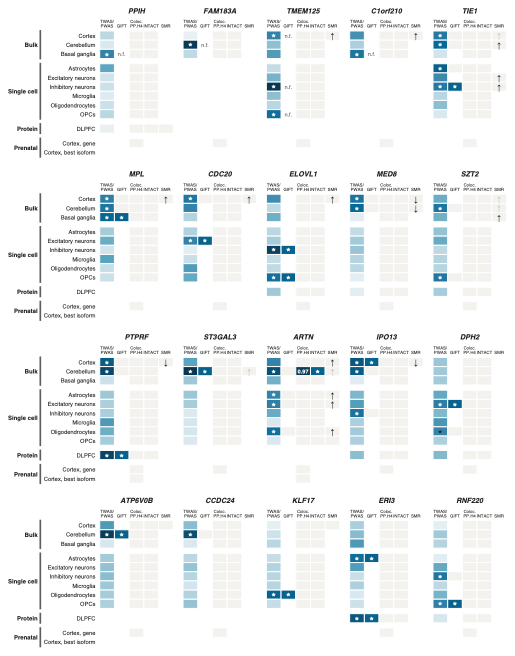

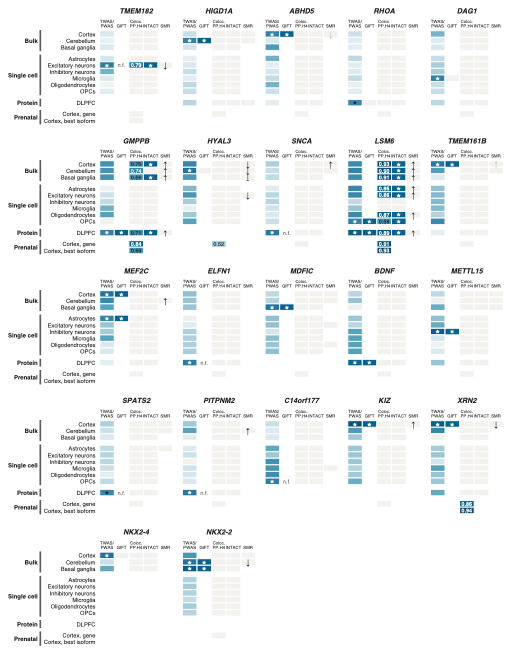
**Supplementary Fig. 6.** **Evidence across contexts for all 42 significant discovery genes. (a) genes 1–20 and (b) genes 21–42**. Rows are contexts grouped by data layer (bulk, single cell, protein, and prenatal) and columns are follow-up analyses. (Rows) Prenatal cortex, best isoform: the highest PP.H4 among the gene’s transcripts. (Columns) TWAS/PWAS: shading shows -log10 P and asterisks mark significance at the discovery Bonferroni threshold. GIFT: asterisks mark genes significant at FDR < 5% in GIFT fine-mapping, conditional on all genes in the LD block. Blank cells marked with n.f. denote genes that could not be fine-mapped because their LD block contained no genome-wide significant ADHD variant. Coloc. PP.H4: posterior probability that ADHD and the gene’s expression or protein shared a causal variant. INTACT: asterisks mark contexts significant at a Bayesian FDR of 5%. SMR: arrows show the direction of effect where the SMR test has an FDR below 5%. An upward arrow denotes higher genetically predicted expression or protein associated with higher ADHD risk. Gray arrows fail the HEIDI test for a single shared variant. Gray: tested but no evidence. Blank: not tested. Prenatal cortex data were used for colocalization only.

TWAS, transcriptome-wide association study; PWAS, proteome-wide association study; GIFT, Gene-based integrative fine-mapping through conditional TWAS; INTACT, Integration of TWAS and Colocalization; SMR, summary-data-based Mendelian randomization; DLPFC, dorsolateral prefrontal cortex; OPCs, oligodendrocyte precursor cells

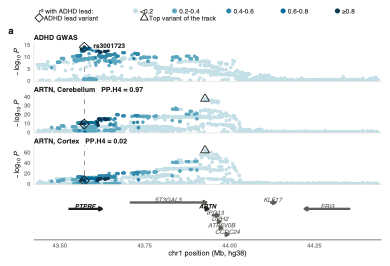

**Supplementary Fig. 7. *ARTN* at 1p34.** Regional association for ADHD and for *ARTN* expression in bulk cerebellum and bulk cortex across the colocalization window (chr1:43.43–44.44 Mb, hg38). Points are colored by r² with the ADHD lead variant (1:43,572,014; diamond; dashed line). The triangle marks the strongest variant in each track. Track titles denote the colocalization PP.H4. *ARTN* expression colocalizes with ADHD in cerebellum (PP.H4 = 0.97) but not in cortex, where the strongest eQTL is a distinct variant (PP.H3 = 0.83). *ARTN* and *PTPRF*, the gene nearest the ADHD lead, are in bold in the gene track.
